# Disentangling prognostic and treatment-specific associations of inflammatory fibroblast programmes in ulcerative colitis

**DOI:** 10.64898/2026.12.17.26370248

**Authors:** Philip W. Voorneveld

## Abstract

**Background and aims:** Inflammatory fibroblast-associated transcription has been associated with non-response to several therapies in inflammatory bowel disease. However, an association with non-response does not necessarily indicate reduced treatment benefit. We investigated whether these associations reflect disease severity, an unfavourable prognosis irrespective of treatment, or differences in treatment benefit.

**Methods:** We analysed mucosal transcriptomic data from 681 patients with ulcerative colitis in three randomized placebo-controlled trials of ustekinumab, golimumab and infliximab. We compared inflammatory fibroblast signatures, their relationships with mucosal characteristics and clinical outcome, and sequential regression models incorporating clinical and molecular inflammation and their interactions with treatment. Related molecular programmes and longitudinal changes were also investigated.

**Results:** Inflammatory fibroblast signatures remained correlated after removal of shared genes. The principal inflammatory fibroblast signature correlated negatively with epithelial differentiation (Spearman r = -0.78 to -0.54). Higher scores were associated with lower odds of recorded mucosal healing in UNIFI in both ustekinumab (OR 0.33, 95% CI 0.21–0.52) and placebo arms (OR 0.37, 95% CI 0.20–0.69). Adjustment for Mayo score had little influence on the estimated signature-by-treatment interaction. Allowing molecular inflammation to interact with treatment shifted the interaction OR from 0.96 to 0.57 (95% CI 0.22–1.46) for this endpoint. This pattern was not consistent across outcomes. Mutual adjustment differentially affected associations for the principal signature and OSM-related measurements. Longitudinal reductions in the principal signature were observed in both randomized arms.

**Conclusions:** An association between inflammatory fibroblast-associated transcription and non-response should not be equated with evidence of treatment resistance. Distinguishing prognostic from treatment-specific associations requires consideration of outcomes in the absence of active treatment and the potentially treatment-dependent associations of related molecular programmes.

## Introduction

A molecular characteristic associated with non-response to treatment is not necessarily a marker of treatment resistance. Patients with this characteristic may derive less benefit from a particular treatment, but they may also have an unfavourable clinical outcome irrespective of the treatment administered. Distinguishing between these possibilities becomes particularly challenging when the molecular characteristic itself is associated with disease severity [1].

Inflammatory fibroblasts in inflammatory bowel disease (IBD) illustrate this problem.

The association between stromal inflammation and non-response to treatment in IBD was described by West et al., who demonstrated that high mucosal expression of oncostatin M (OSM) was associated with non-response to anti-TNF therapy and that OSM induced a pro-inflammatory transcriptional response in intestinal stromal cells [2]. Single-cell transcriptomic studies subsequently identified distinct inflammatory fibroblast populations, characterized by the expression of genes such as IL11 and IL13RA2, and linked their transcriptional signatures to non-response to anti-TNF therapy [3]. The observation that related stromal transcriptional programmes were also associated with non-response to therapies targeting different inflammatory pathways [4] raised the possibility that inflammatory fibroblasts contribute to a common mechanism of treatment resistance. However, this observation also raises an alternative question: if the same molecular programme is associated with non-response to mechanistically distinct therapies, to what extent is this association treatment-specific?

The interpretation of these associations is further complicated by what is being measured. In bulk mucosal biopsies, an inflammatory fibroblast signature may reflect differences in fibroblast abundance, transcriptional changes within fibroblast populations or broader changes in the cellular composition of the mucosa. Furthermore, signatures derived from distinct fibroblast populations and those derived from differences between responders and non-responders are often used to describe the same biological phenomenon, despite considerable differences in their gene composition.

Disease severity presents an additional analytical problem. Inflammation may be associated with an unfavourable clinical outcome but may also influence the benefit derived from a treatment directed against that inflammation. Consequently, accounting for disease severity in the analysis of treatment outcome requires consideration not only of its association with outcome but also of whether this association differs between treatment arms.

In the present study, we used publicly available mucosal transcriptomic data from three randomized placebo-controlled trials in ulcerative colitis (UC) to address four questions. First, to what extent do different inflammatory fibroblast signatures capture the same transcriptional programme? Second, how does this programme relate to clinical and molecular characteristics of the inflamed mucosa? Third, does its association with clinical outcome differ between active treatment and placebo, and how does this depend on accounting for disease severity? Finally, to what extent are these associations shared by other molecular programmes, and how do these programmes change during treatment?

## Materials and methods

### Study design and analytical framework

We conducted a secondary exploratory analysis of publicly available transcriptomic data to distinguish the relationships of inflammatory fibroblast-associated transcription with mucosal disease characteristics, clinical outcome and treatment benefit (Figure 1).

**Figure 1.**
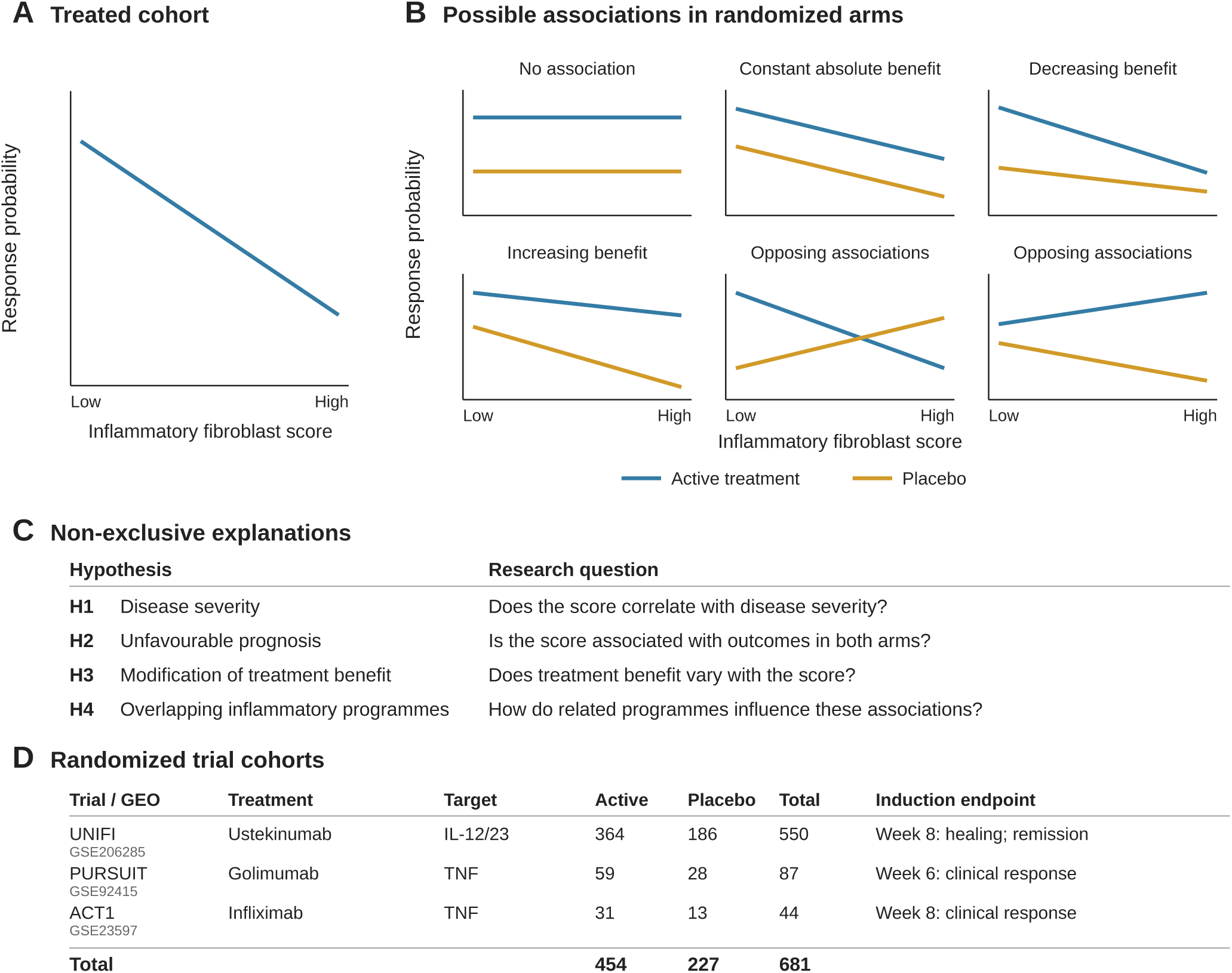
Analytical framework and randomized trial cohorts. A, Hypothetical association between baseline inflammatory fibroblast score and response probability in a treated-only cohort. B, Six hypothetical relationships between score, treatment allocation and outcome probability; vertical differences between curves represent absolute treatment benefit. These are illustrative scenarios, not fitted data. C, Four non-exclusive explanations investigated in the study: disease severity, unfavourable prognosis, modification of treatment benefit and overlapping inflammatory programmes. D, Baseline transcriptomic populations and deposited induction endpoints for the three randomized trials. The 681 patients represent transcriptomic subsets, not total trial enrolment.

### Patient cohorts and transcriptomic data

Candidate datasets were identified through targeted GEO metadata searches and review of trial registrations, local inventories, EMA-approved UC indications and relevant publications. Eligibility required public pretreatment UC mucosal expression linked at patient level to randomized active/placebo allocation and induction outcome. This was not a systematic review. The candidate register and exclusion reasons are provided in the Extended Methods. Individual rescue or crossover timing could not be verified for all longitudinal samples.

Three cohorts were included: UNIFI (GSE206285; 550 patients, 364 ustekinumab/186 placebo), PURSUIT (GSE92415; 87 patients, 59 golimumab/28 placebo) and ACT1 (GSE23597; 44 patients, 31 infliximab/13 placebo). These 681 patients represent transcriptomic subsets rather than the full trial populations [5, 6, 7, 8, 9].

The principal outcome in UNIFI was mucosal healing at week 8, comprising combined histological and endoscopic improvement, with endoscopic improvement defined as a Mayo endoscopic subscore of 0 or 1. Clinical remission, defined as a total Mayo score of ≤ 2 with no individual subscore >1, was investigated as a separate outcome [5, 6]. Both outcomes were obtained from the publicly deposited clinical metadata. Patients with available outcome measurements were included in the respective analyses, resulting in slightly different analytical populations. In PURSUIT and ACT1, the outcomes were clinical response at weeks 6 and 8, respectively. All outcomes were coded such that achievement of the favourable clinical outcome corresponded to a value of 1.

As the datasets differed in treatment, outcome definitions, assessment times and transcriptomic platforms, the cohorts and clinical outcomes were analysed separately.

Additional treated-only datasets supported historical outcome and longitudinal analyses. Deposited processed expression matrices were used; probe mapping, platform-specific processing and cohort overlap are detailed in the Extended Methods.

### Inflammatory fibroblast transcriptional signatures

We considered six principal definitions of inflammatory fibroblast-associated transcription, together with a generic fibroblast identity signature (genFib) as a biological comparator. This comparator was included to distinguish transcription associated with the inflammatory phenotype from transcription characteristic of fibroblasts more broadly, not to estimate fibroblast abundance. Additional stromal and inflammatory gene sets were included for comparison, resulting in a total of 16 transcriptional definitions for the initial analyses.

The principal atlas-derived signature, iFib-25, comprised the first 25 inflammatory fibroblast markers ranked in the Garrido-Trigo atlas by the difference in log_2_(CPM + 1) between the target and highest-expressing other cell population, among genes with target mean CPM >10. AC093772.1 was unavailable in all three trials; the remaining 24 genes were scored without replacement [10].

Other principal definitions were iFib-10 (a literature-informed 10-gene signature), iFib-32 (32 genes), IL11, Arijs-5 and Li-5. iFib-10 was assembled from genes implicated in inflammatory fibroblast biology; the exact per-gene inclusion criteria and chronology could not be reconstructed. iFib-32 retained measured candidates from the top 50 atlas markers with Pearson item-rest correlation ≥ 0.5 in every trial baseline cohort. Trial expression but not outcome labels contributed to its construction. Arijs-5 and Li-5 are equal-weight adaptations of outcome-derived gene sets, not reproductions of the original classifiers [11, 12].

The genFib comparator comprised the first 25 broad fibroblast markers ranked by the same atlas rule and shared no genes with the six principal definitions; it is not a measure of total fibroblast abundance.

The Friedrich M4 and M5 modules and seven published fibroblast-state-associated gene lists from Thomas et al. were included as additional comparators. The latter gene lists were scored without incorporating the direction of differential expression and were therefore not interpreted as validated measures of individual fibroblast-state activity [4, 13].

The origin, gene composition, selection criteria and platform-specific gene coverage of all transcriptional definitions are provided in Supplementary Tables T1 and T2.

### Calculation of transcriptional signature scores

For each gene, expression was standardized across randomized UC pretreatment samples (excluding healthy controls), using the sample standard deviation:

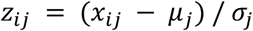

where *x_i_*_j_ represents the expression of gene j in patient i, and *μ*_j_ and *σ*_j_ represent the mean and standard deviation of that gene across the baseline cohort.

For a signature comprising k measured genes, the signature score for each patient was calculated as the unweighted mean of the corresponding standardized gene expression values:

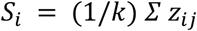

Genes unavailable on the respective transcriptomic platform were omitted, without imputation or substitution.

For analyses of treatment outcome, the resulting signature scores were subsequently standardized to a mean of zero and a standard deviation of one across the entire eligible baseline cohort, before separation into treatment arms or exclusion of patients with missing outcome data. This ensured that a one-standard-deviation increase in signature score represented the same change in both treatment arms within a cohort.

As standardization was performed separately within each cohort, the resulting scores represent relative expression within a cohort rather than absolute gene expression levels that can be compared directly between transcriptomic platforms.

### Relationship between transcriptional signatures and their cellular expression

The extent to which the different inflammatory fibroblast signatures contained the same genes was assessed using the number of shared genes and the Jaccard index, defined as the number of genes shared by two signatures divided by the total number of unique genes in both signatures.

Concordance between signature scores was assessed using Spearman’s rank correlation coefficient in pretreatment mucosal biopsies from each of the three randomized trial cohorts.

As correlations between transcriptional signatures may partly arise from the inclusion of the same genes in both signatures, we repeated the correlation analyses after removing the shared genes from both signatures. This allowed us to investigate whether the relationship between two signatures extended beyond their common gene membership. Correlations were not calculated when removal of shared genes left one of the signatures without measurable genes.

For cellular characterization, we calculated mean gene-z scores across 19 pooled atlas cell populations using log_2_(CPM + 1) group means. This is not independent validation for atlas-derived signatures.

Independent cellular characterization used 39 pretreatment inflamed colonic or rectal biopsies from 21 Oxford TAURUS UC donors (GSE282122). Counts were aggregated by donor and cell population, normalized to CPM and log_2_(CPM + 1) transformed. A common gene-wise reference from 145 eligible broad-lineage donor units was applied to both broad and fine states [13, 14].

Both signatures were evaluated across broad cellular lineages and published fibroblast and perivascular cell states. The detection of OSM and OSMR transcripts was additionally quantified across annotated cell populations. Broad-lineage and major-cell-population summaries required a minimum of 50 cells per donor-population combination, whereas fibroblast and perivascular cell-state summaries required a minimum of 20 cells. Population-level summaries were restricted to populations with at least three eligible donors.

### Association between inflammatory fibroblast-associated transcription and disease severity

The clinical measure of disease severity was the total Mayo score, which was available for UNIFI and PURSUIT. Additional measurements in UNIFI included serum C-reactive protein, faecal calprotectin and histological grades of epithelial and lamina propria neutrophil infiltration. The grading definition of the deposited lamina propria neutrophil variable could not be independently verified, and analyses involving this variable were therefore considered exploratory.

The historical 20-gene inflammation score was revised by excluding MMP1, MMP3 and CHI3L1 to avoid shared membership with the six principal fibroblast definitions. SAA1 was unavailable in all trials, yielding 16 measurable genes in the revised 17-gene score and 19 in the historical score. The latter was retained for sensitivity analyses.

A fixed 10-gene epithelial differentiation programme was included as a measure of mucosal transcription.

Spearman correlations used pairwise available measurements, with log_10_ CRP and faecal calprotectin and Bonett–Wright-style 95% confidence intervals. LOWESS was used for descriptive visualization. Ordinal measurements were summarized by medians and interquartile ranges [15].

Nested ordinary least-squares models explained signature scores using clinical, histological, biochemical, molecular inflammation and epithelial differentiation variables as available. Continuous predictors were standardized in common complete-case populations (UNIFI n = 452, PURSUIT n = 87, ACT1 n = 44); histological grades entered as indicators. Adjusted *R*^2^ and incremental changes were evaluated using 800 paired patient-level bootstrap resamples.

### Distinguishing prognostic from treatment-specific associations

Several hypothetical relationships between a molecular characteristic, clinical outcome and treatment allocation are illustrated in Figure 1. To distinguish these possibilities, we investigated the association between each transcriptional signature and clinical outcome in both the active-treatment and placebo arms of the randomized trials.

For each signature and cohort-endpoint combination, we fitted a logistic regression model containing the standardized signature score, randomized treatment allocation and an interaction between these variables:

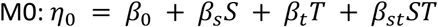

Here *η*_0_ = logit(*p*_0_), p is the probability of a favourable outcome, S the standardized signature and T randomized allocation (0 placebo, 1 active).

In this model, the association between the signature score and outcome in the placebo arm is given by *β_s_*. In the active-treatment arm, the corresponding association is given by *β_s_* + *β_st_*. Exponentiation of these coefficients provides the odds ratios for a one-standard-deviation increase in signature score in the respective treatment arms:

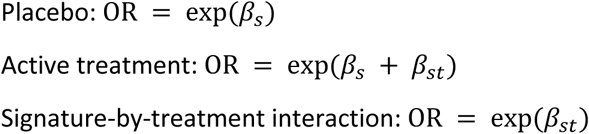

The interaction odds ratio therefore represents the ratio of the two arm-specific odds ratios. An interaction odds ratio of 1 indicates that the association between the signature and outcome is identical on the log-odds scale in the two treatment arms. An interaction odds ratio below 1 indicates a lower signature-associated odds ratio in the active-treatment arm than in the placebo arm.

This distinction is important because statistical significance in one treatment arm but not in the other does not establish that the associations differ between the treatment arms. The interaction term directly estimates this difference.

However, treatment interactions are dependent on the scale on which they are evaluated. An absence of interaction on the log-odds scale does not necessarily imply that the absolute difference in outcome probability between active treatment and placebo remains constant across the range of signature scores. We therefore additionally investigated treatment-associated differences in absolute outcome probabilities, as described below.

### Sequential adjustment for clinical and molecular disease severity

We therefore extended the unadjusted model (M0) by sequentially introducing clinical and molecular measures of disease severity (Figure 5A).

The first adjusted model included the total Mayo score (C) as a measure of clinical disease severity:

M1: add *β_C_ C* to the linear predictor of M0.

This model accounts for differences in clinical disease severity but assumes that the association between the Mayo score and outcome on the log-odds scale is the same in both treatment arms. However, disease severity may itself be associated with the benefit derived from treatment. To avoid imposing an identical relationship between clinical disease severity and outcome in both treatment arms, we subsequently included an interaction between the Mayo score and treatment allocation:

M2: add *β_CT_ CT* to the linear predictor of M1.

The clinical severity of UC does not necessarily capture all aspects of inflammation within the mucosal tissue. We therefore additionally introduced the 17-gene molecular inflammation score (I):

M3: add *β_I_ I* to the linear predictor of M2.

As in M1, this model assumes that the association between the newly introduced covariate and outcome is identical on the log-odds scale in the two treatment arms. This assumption is particularly relevant when investigating anti-inflammatory treatments. The extent of mucosal inflammation may be associated with an unfavourable outcome in the absence of treatment, while simultaneously influencing the benefit derived from a treatment directed against that inflammation.

If molecular inflammation and inflammatory fibroblast-associated transcription are correlated, imposing an identical relationship between molecular inflammation and outcome in both treatment arms could influence the estimated signature-by-treatment interaction. We therefore allowed the association between molecular inflammation and outcome to differ between the treatment arms by including a molecular inflammation-by-treatment interaction:

M4: add *β_IT_ IT* to the linear predictor of M3.

Each model has its own re-estimated coefficients; the notation specifies added terms, not fixed coefficients from previous fits. C and I denote baseline-standardized Mayo and molecular inflammation, respectively.

All five models used identical endpoint-specific populations (UNIFI healing n = 542, remission n = 550, PURSUIT n = 87). ACT1 (n = 44) lacked Mayo and contributed M0 only. Thus changes across tiers do not reflect changing patient composition.

Changes in regression coefficients following adjustment were interpreted as changes in conditional statistical associations. They were not considered direct estimates of the proportion of an association attributable to disease severity, as such changes may also reflect correlations between predictors, the non-collapsibility of odds ratios or other aspects of model specification.

### Modelled outcome probabilities and absolute treatment benefit

Although odds ratios are useful for quantifying associations between transcriptional signatures and treatment outcome, they do not directly indicate the clinical benefit that patients may derive from treatment. The same treatment odds ratio can correspond to different absolute improvements in outcome probability, depending on the probability of achieving the outcome without active treatment.

For each value of the signature score, we calculated the predicted outcome probability for every patient in the corresponding analytical population, first setting treatment allocation to active treatment and subsequently to placebo. The signature score was set to the same specified value for all patients, while retaining their observed clinical and molecular inflammation measurements.

The resulting probabilities were averaged across the analytical population, a procedure referred to as marginal standardization. The standardized probability under treatment allocation t at signature value s was calculated as:

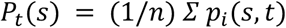

where *p_i_*(*s*, *t*) is the modelled probability for patient i, conditional on the specified signature score and treatment allocation and the patient’s observed covariate values.

Absolute treatment benefit at each signature value was expressed as the difference between the two standardized probabilities:

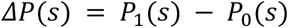

Predictions for iFib-25, iFib-10 and Li-5 used M0, M2 and M4 where available, restricted to the central 90% of the observed signature distribution. The grid contained 40 equally spaced values plus the observed 25th, 50th and 75th percentiles.

Pointwise 95% uncertainty intervals were obtained from 4,000 draws from the multivariate normal distribution defined by the estimated regression coefficients and their covariance matrix. The same coefficient draws were used to calculate the probabilities under active treatment and placebo, thereby retaining the covariance between the two predictions when calculating the uncertainty around their difference.

These estimates represent model-based standardized contrasts across the signature-score distribution rather than observed treatment effects within randomized biomarker-defined subgroups. The uncertainty intervals reflect uncertainty in the estimated model coefficients conditional on the observed distribution of covariates.

### Comparison with other inflammation-associated transcriptional programmes

To investigate this, we extended our analyses to a total of 22 molecular measurements representing stromal, myeloid, epithelial and cytokine-associated transcriptional programmes. These included previously described stromal modules, inflammatory monocyte and macrophage signatures, neutrophil-associated transcription, TREM1, OSM and OSMR, and transcriptional programmes associated with IL-1, TNF, interferon, JAK–STAT and IL-23/Th17 signalling.

All multigene programmes were scored using the same procedure as the inflammatory fibroblast signatures. Single-gene measurements were standardized across the corresponding baseline cohort. The composition and origin of the transcriptional programmes are provided in Supplementary Tables T1 and T2.

The molecular inflammation score was evaluated as a predictor through M2 only, because M3/M4 would duplicate the predictor.

### Relationship between inflammatory fibroblast-associated transcription and OSM

We therefore investigated the relationship between iFib-25 and three OSM-related measurements: expression of OSM, expression of OSMR and a composite six-gene OSM-associated transcriptional programme comprising OSM, OSMR, IL6, IL11, IL13RA2 and LIF. The latter was used as a composite measure of related transcription rather than a validated measure of OSM pathway activity.

Correlations between iFib-25 and these measurements were assessed separately within each cohort using Spearman’s rank correlation coefficient.

As the composite OSM programme contained two genes also present in iFib-25 (IL11 and IL13RA2), we repeated the correlation analyses after removing these genes from both signatures. In a separate analysis, we calculated partial Spearman correlations to investigate the relationship between iFib-25 and each OSM-related measurement after accounting for the 17-gene molecular inflammation score. Partial correlations were obtained by correlating the residuals of the ranked molecular measurements after regression on the ranked inflammation score.

### Mutual adjustment of inflammatory fibroblast and OSM-associated transcription

To investigate this, we compared regression models in which iFib-25 and an OSM-related measurement were included separately with models in which both measurements were included simultaneously.

For the unadjusted joint model (J0), we extended M0 to include the OSM-related measurement (O) and its interaction with treatment:

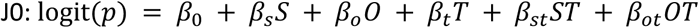

OSM, OSMR and the composite OSM programme were investigated in separate joint models.

We subsequently included clinical disease severity and its interaction with treatment (J2), followed by molecular inflammation and its interaction with treatment (J4). These joint models therefore corresponded to adjustment models M0, M2 and M4, respectively.

For each molecular measurement, we compared the estimated arm-specific associations and treatment interaction odds ratios before and after inclusion of the other measurement. Comparisons were made between models fitted to the same analytical population.

### Association with previous anti-TNF exposure

Information on previous anti-TNF exposure was available for UNIFI, comprising 281 previously exposed and 269 previously unexposed patients. Previous exposure was defined according to the deposited clinical information and was not necessarily indicative of previous treatment failure.

Baseline medians and interquartile ranges were compared descriptively. Exploratory within-exposure M0 models were fitted for iFib-25, OSM, OSMR and the composite OSM programme; no three-way exposure interaction was tested.

### Longitudinal changes in mucosal transcription

Paired expression measurements were available at baseline and week 6 in PURSUIT, and at baseline and weeks 8 and 30 in ACT1.

For cross-sectional analyses, standardizing expression separately within each cohort accounts for differences in expression distributions between datasets. However, applying the same procedure independently at each visit would remove changes in mean expression between visits and could therefore obscure treatment-associated changes in transcription.

For the longitudinal analyses, the gene-specific means and standard deviations calculated from the baseline population were therefore retained and applied to expression measurements at all subsequent visits. Similarly, the parameters used for final signature-level standardization were derived from the baseline population and retained for follow-up measurements. Consequently, changes in signature scores represent changes relative to the original baseline expression distribution.

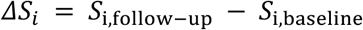

Mean paired changes and Student-t 95% confidence intervals were calculated by original randomized allocation. Active-minus-placebo differences used Welch standard errors and Satterthwaite degrees of freedom.

To investigate the relationship between longitudinal transcriptional changes and clinical outcome, we additionally stratified patients according to achievement of clinical response at the respective follow-up visits. These analyses were interpreted descriptively, particularly for the smaller response-defined groups in the placebo arms.

As the patients contributing paired biopsies at weeks 8 and 30 in ACT1 were not necessarily the same, differences between the two follow-up analyses could reflect differences in the included patients rather than longitudinal changes in transcription. We therefore performed a separate analysis restricted to the 22 patients with expression measurements available at all three visits (16 infliximab and six placebo). This allowed us to characterize the longitudinal trajectories of the different molecular programmes within the same patient population.

### Supporting analyses in additional treatment cohorts

Historical treated-only analyses included PROgECT golimumab (GSE212849, n = 84, W6 healing), Leuven infliximab (GSE16879, n = 24, deposited response) and vedolizumab (GSE73661, n = 41). The historical vedolizumab endpoint was the first nonmissing R/NR label under lexicographic sorting of deposited visit strings (17 W6, 13 W12, 11 W52), not a uniform chronological endpoint [16, 11, 17].

Historical Firth models used within-cohort standardized scores and adjustment for the historical 20-gene inflammation score, except when it was the predictor. Wald intervals used the final inverse-information covariance [18].

Supporting longitudinal analyses included infliximab (GSE16879 and GSE73661, W4–6), vedolizumab (GSE73661, W6, W12, W52) and tofacitinib (GSE245890, W24). Leuven patient overlap remains unresolved. Tofacitinib had 27 baseline reference profiles and 12 paired profiles without linked response labels; duplicate P38 W24 columns were averaged before log transformation, with an exclusion sensitivity analysis [11, 17, 19].

As these datasets did not provide corresponding randomized placebo comparisons for the analyses performed, they were used to characterize molecular associations and longitudinal changes during treatment rather than to estimate treatment-specific effects or compare the efficacy of different therapies.

### Exploratory individual gene analyses

Exploratory gene analyses used the union of iFib-10, iFib-25, iFib-32, Li-5, OSM and OSMR (46 genes, 45 measurable), yielding 720 estimable fits under the same regression framework.

### Statistical considerations

All analyses were performed separately for each cohort and clinical outcome. No pooled treatment interaction estimate was calculated across trials because of differences in therapies, outcome definitions, assessment times and analytical populations.

Logistic regression models in the randomized cohorts were fitted by ordinary maximum likelihood. Arm-specific and interaction odds ratios were reported with nominal 95% Wald confidence intervals. Confidence intervals for derived regression contrasts accounted for the covariance between the corresponding model coefficients.

Missing clinical and outcome measurements were not imputed. Analyses were restricted to patients with the measurements required for the respective analysis. Comparisons between separate and joint regression models were performed using matched analytical populations.

Benjamini–Hochberg correction was applied within analysis-specific families: severity by cohort and measure family (reduced-overlap analyses by cohort and target); unadjusted arm associations by cohort-endpoint and arm; interactions by cohort-endpoint and model across the available signature inventory (16 or 22); individual genes by cohort-endpoint, model and contrast. Nominal p and adjusted q <0.05 were distinct reporting thresholds where applicable [20].

The molecular measurements investigated in this study were observational, even when obtained from patients participating in randomized trials. Randomized treatment allocation allowed us to investigate differences in molecular associations between treatment arms but did not establish causal relationships between the molecular characteristics themselves and clinical outcome.

The Extended Methods and methodological audit document dataset processing, model implementation, numerical validation and remaining provenance gaps. Supplementary Tables T1–T14 contain the reported results. Repository identifiers and ethics statements remain to be finalized.

## Results

### Characterization and concordance of inflammatory fibroblast transcriptional signatures

The analytical framework (Figure 1) was evaluated in 681 patients from three randomized placebo-controlled trials.

We first investigated to what extent previously described inflammatory fibroblast signatures differed in their gene composition and whether these differences resulted in different molecular measurements. We selected six definitions of inflammatory fibroblast-associated transcription, together with genFib as a biological comparator (Figure 2A). Although several genes, including IL11 and IL13RA2, were present in multiple signatures, the overlap in gene composition varied considerably. Our principal atlas-derived signature (iFib-25) and the expression-concordant signature (iFib-32) shared 18 genes, whereas the previously published Arijs-5 and Li-5 signatures shared three genes. genFib did not share any genes with the six inflammatory fibroblast definitions (Figure 2B).

**Figure 2.**
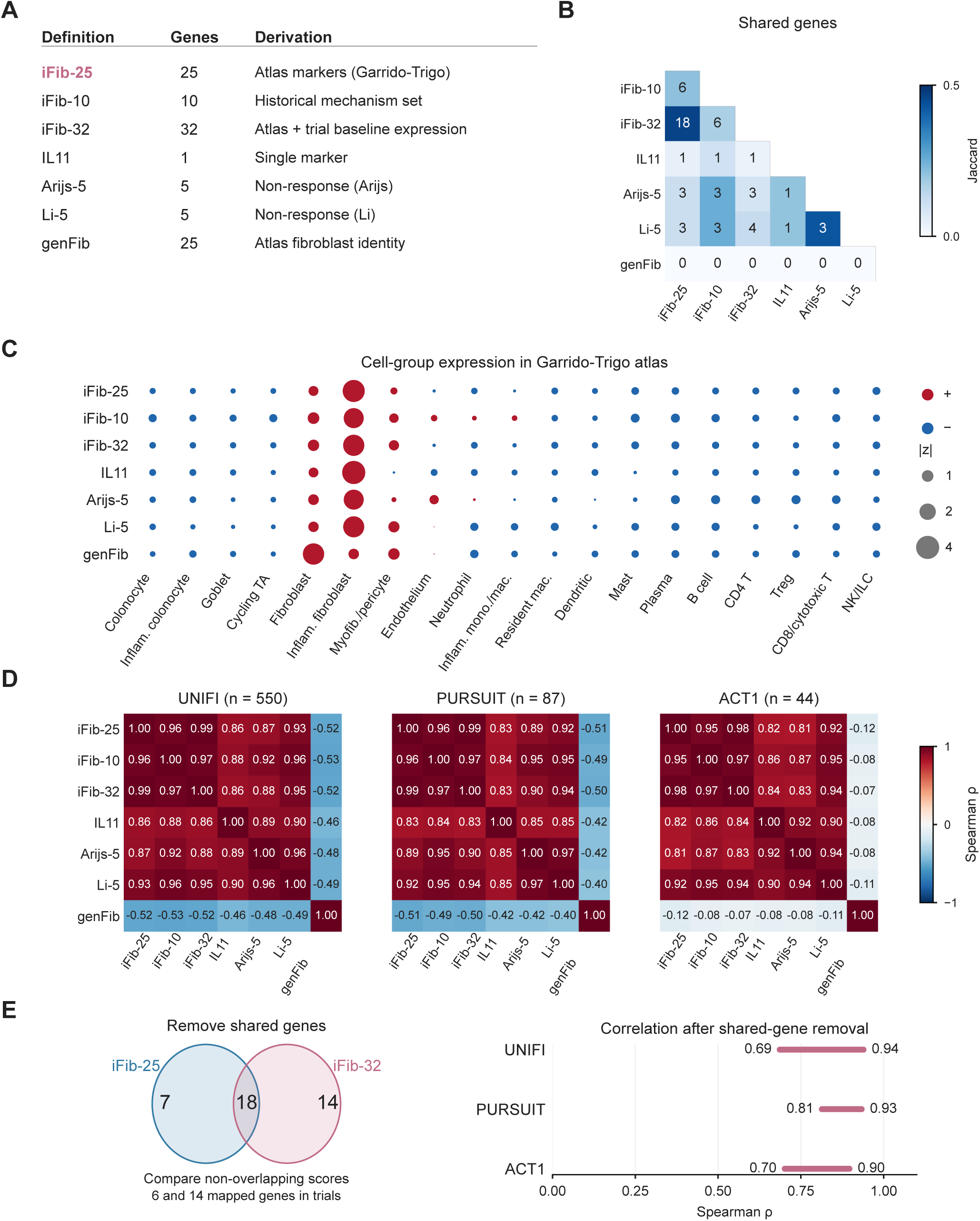
Characterization and concordance of inflammatory fibroblast transcriptional signatures. A, Seven principal molecular definitions, defined gene counts and derivation. iFib-10 is literature-informed; exact per-gene selection provenance remains incomplete. B, Pairwise shared-gene counts and Jaccard indices (colour). C, Pooled expression scores across 19 annotated cell groups in the Garrido-Trigo atlas; dot area represents the absolute mean gene-wise standardized expression, and colour indicates its sign (red, positive; blue, negative). Dagger denotes definitions informed by the same atlas; this is not independent validation. D, Spearman correlation matrices for baseline scores in UNIFI, PURSUIT and ACT1. E, Example of iFib-25/iFib-32 shared-gene removal (defined membership shown; six and 14 unique genes mapped, respectively) and ranges of Spearman correlations for the ten estimable pairs of principal inflammatory fibroblast definitions after removal of shared genes. A reduced correlation was unavailable where no measurable unique genes remained. genFib, generic fibroblast identity signature.

Despite these differences in gene composition, all six inflammatory fibroblast definitions showed preferential expression in the inflammatory fibroblast population of the Garrido-Trigo single-cell atlas. genFib, in contrast, showed greater expression in the broader fibroblast population (Figure 2C). Additional stromal and inflammatory gene sets showed more heterogeneous cellular expression patterns (Supplementary Figure S1).

As several of our signatures were derived from this atlas, their cellular expression was additionally investigated in the independent Oxford TAURUS single-cell dataset. The highest iFib-25 scores were observed in the THY1-positive, FAP-positive and PDPN-positive inflammatory fibroblast population, whereas genFib was more broadly expressed across fibroblast populations (Supplementary Figure S10; Supplementary Table T14).

The six inflammatory fibroblast definitions were strongly correlated in baseline mucosal biopsies from all three randomized trial cohorts, despite their different origins and gene compositions. In contrast, genFib correlated negatively with the inflammatory fibroblast signatures (Figure 2D).

Correlations between transcriptional signatures may partly arise from the inclusion of the same genes in both signatures. To investigate the contribution of shared gene membership to the observed correlations, we removed the overlapping genes from both signatures and recalculated their correlation. For example, removal of the shared genes from iFib-25 and iFib-32 reduced their correlation in UNIFI from 0.99 to 0.69. Across the ten signature pairs for which this analysis was possible, the resulting correlations ranged from 0.69 to 0.94 in UNIFI, with similarly strong correlations in PURSUIT and ACT1 (Figure 2E and Supplementary Figure S1).

The concordance of the inflammatory fibroblast signatures despite differences in gene membership, together with their negative correlations with genFib, indicates that these scores distinguish related inflammatory transcriptional patterns from the broader fibroblast identity programme.

### Relationship with disease severity and epithelial differentiation

The inflammatory fibroblast signatures were positively correlated with most measures of disease severity, whereas genFib generally showed correlations in the opposite direction (Figure 3A and Supplementary Figure S3). iFib-25 correlated positively with total Mayo score in UNIFI (ustekinumab; r = 0.29, 95% CI 0.21 to 0.36, q < 0.001) and PURSUIT (golimumab; r = 0.43, 95% CI 0.23 to 0.59, q < 0.001) (Figure 3B). Here and below, r denotes Spearman’s correlation coefficient and q the Benjamini–Hochberg-adjusted p-value.

**Figure 3.**
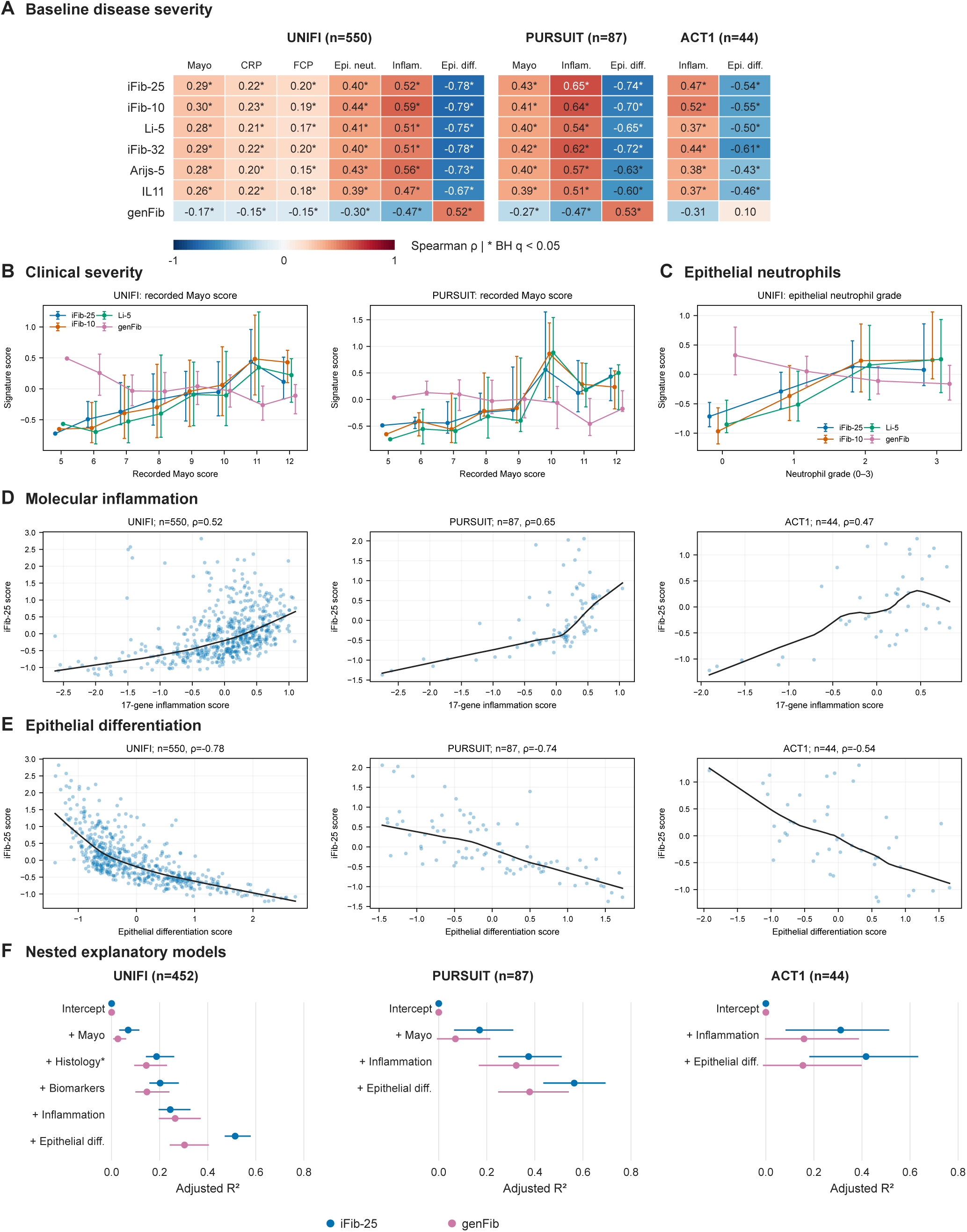
Relationship with disease severity and epithelial differentiation. A, Spearman correlations between seven principal definitions and available clinical, biochemical, histological and molecular measurements in randomized baseline cohorts. Asterisks indicate Benjamini–Hochberg q < 0.05 within cohort and measurement family. B–C, Signature scores by recorded total Mayo score and epithelial neutrophil grade, respectively. D–E, Individual baseline iFib-25 scores against the revised 17-gene inflammation score and epithelial differentiation score, respectively; Spearman coefficients and patient counts are shown. F, Adjusted *R*^2^ from nested linear models explaining iFib-25 or genFib scores in fixed complete-case populations; intervals from 800 patient-level bootstrap resamples. UNIFI histology includes epithelial and lamina propria neutrophil grades; the latter has unverified coding. CRP, C-reactive protein; FCP, faecal calprotectin. The inflammation score excludes genes shared with the six principal inflammatory fibroblast definitions.

In UNIFI, where biochemical and histological measurements were additionally available, iFib-25 correlated positively with C-reactive protein (r = 0.22, 95% CI 0.14 to 0.30, q < 0.001), faecal calprotectin (r = 0.20, 95% CI 0.11 to 0.28, q < 0.001) and epithelial neutrophil infiltration (r = 0.40, 95% CI 0.32 to 0.48, q < 0.001) (Figure 3C and Supplementary Figure S2). No significant correlation was observed with the recorded lamina propria neutrophil grade (r = -0.05, 95% CI -0.14 to 0.03, q = 0.271). As the grading definition could not be verified, the biological significance of this observation remains unclear (Supplementary Figure S3).

The correlations with clinical and biochemical measures of disease severity were generally weaker than those with molecular inflammation. To avoid shared gene membership, we used an inflammation score from which genes present in the inflammatory fibroblast signatures had been excluded. iFib-25 correlated positively with this score in UNIFI (r = 0.52, 95% CI 0.45 to 0.58, q < 0.001), PURSUIT (r = 0.65, 95% CI 0.49 to 0.77, q < 0.001) and ACT1 (infliximab; r = 0.47, 95% CI 0.19 to 0.68, q = 0.003) (Figure 3D).

The strongest correlations, however, were observed between inflammatory fibroblast-associated transcription and epithelial differentiation. iFib-25 correlated negatively with epithelial differentiation in UNIFI (r = -0.78, 95% CI -0.82 to -0.74, q < 0.001), PURSUIT (r = -0.74, 95% CI -0.83 to -0.61, q < 0.001) and ACT1 (r = -0.54, 95% CI -0.73 to -0.27, q < 0.001) (Figure 3E). Thus, biopsies with high inflammatory fibroblast scores were characterized not only by increased expression of inflammation-associated genes but also by reduced expression of genes associated with differentiated intestinal epithelial cells.

In UNIFI, clinical disease severity accounted for a relatively small proportion of the variation in iFib-25 scores (adjusted *R*^2^ = 0.07). Inclusion of histological and biochemical measurements increased the adjusted *R*^2^ to 0.20, and subsequent inclusion of molecular inflammation increased it to 0.24. Addition of the epithelial differentiation score resulted in a considerably larger increase in the adjusted *R*^2^, to 0.51. A similar increase following inclusion of epithelial differentiation was observed in PURSUIT and ACT1 (Figure 3F; Supplementary Table T3).

In UNIFI, the addition of molecular inflammation increased adjusted *R*^2^ by 0.04, whereas epithelial differentiation increased it by a further 0.27. Thus, epithelial differentiation accounted for considerably more additional variation in iFib-25 scores than the molecular inflammation score in this sequential model.

### Associations with clinical outcome in active-treatment and placebo arms

We first investigated the associations between baseline transcriptional scores and clinical outcomes without adjustment for disease severity. In UNIFI, mucosal healing at week 8 was recorded in 56 of 358 patients receiving ustekinumab (15.6%) and 27 of 184 patients receiving placebo (14.7%). Clinical remission was achieved in 49 of 364 patients receiving ustekinumab (13.5%) and 14 of 186 patients receiving placebo (7.5%). In PURSUIT, clinical response at week 6 was achieved in 32 of 59 patients receiving golimumab (54.2%) and 11 of 28 patients receiving placebo (39.3%). In ACT1, clinical response at week 8 was achieved in 24 of 31 patients receiving infliximab (77.4%) and five of 13 patients receiving placebo (38.5%) (Figure 4A).

**Figure 4.**
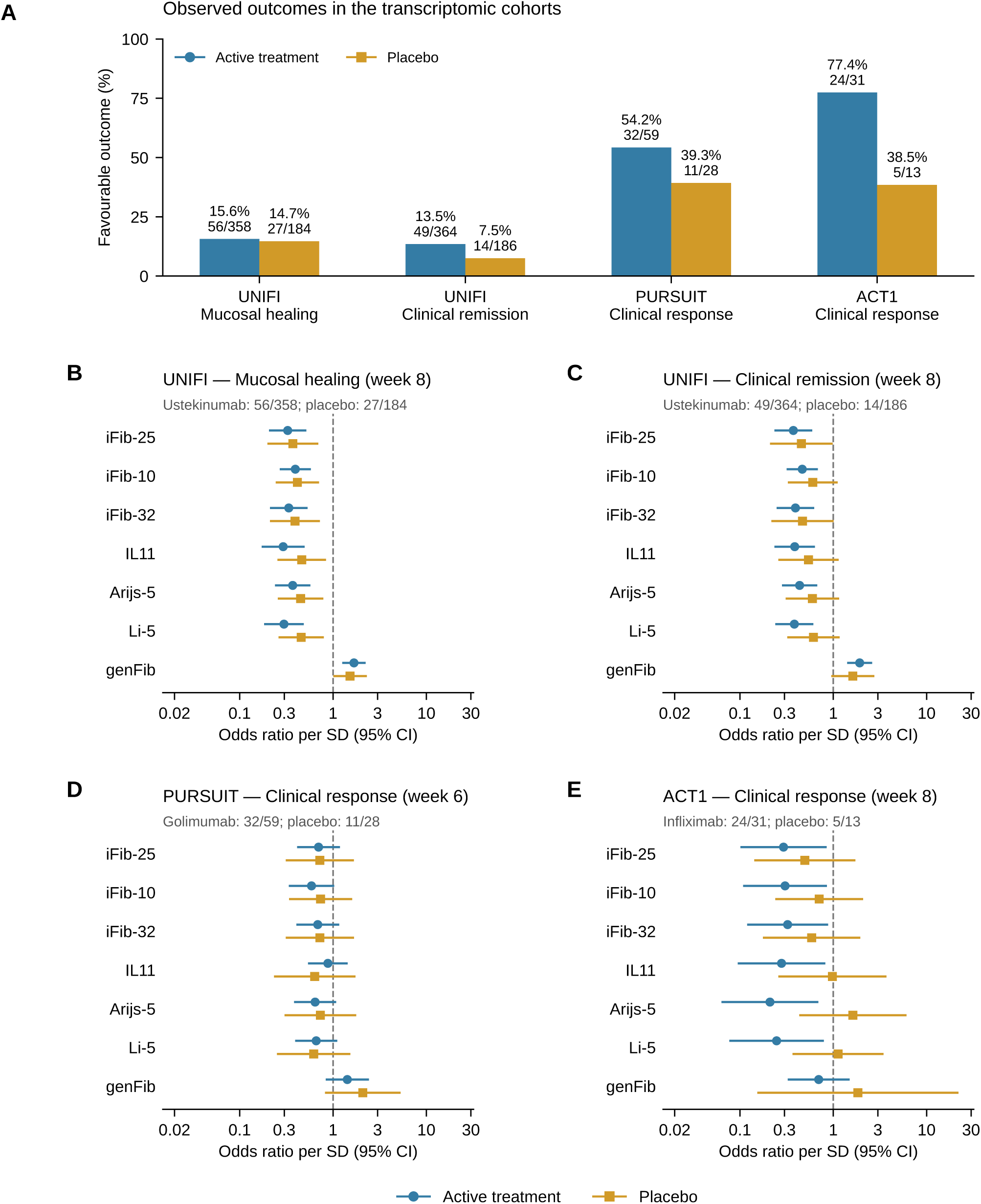
Unadjusted associations with clinical outcome by randomized treatment arm. A, Observed favourable outcome proportions and event counts among patients with available endpoint data. B–E, Arm-specific odds ratios per baseline-cohort standard deviation of each signature with nominal 95% Wald confidence intervals, for UNIFI week-8 mucosal healing, UNIFI week-8 clinical remission, PURSUIT week-6 clinical response and ACT1 week-8 clinical response, respectively. Odds ratios below one indicate lower odds of the favourable outcome. UNIFI mucosal healing comprises histological and endoscopic improvement (Mayo endoscopic subscore 0 or 1); observed proportions describe transcriptomic subsets. Active treatment is blue and placebo ochre.

In patients receiving ustekinumab, higher inflammatory fibroblast signature scores were associated with a lower probability of mucosal healing. For iFib-25, each standard deviation increase in the baseline score was associated with an odds ratio of 0.33 (95% CI 0.21–0.52). However, a similar association was observed in patients receiving placebo (OR 0.37, 95% CI 0.20–0.69). Comparable associations were observed for the other inflammatory fibroblast signatures, despite differences in their gene composition and origin. genFib, in contrast, was positively associated with mucosal healing in both treatment arms (Figure 4B).

Similar findings were obtained when clinical remission was used as the outcome in UNIFI. Higher iFib-25 scores were associated with lower odds of clinical remission in both the ustekinumab (OR 0.37, 95% CI 0.23–0.59) and placebo arms (OR 0.46, 95% CI 0.21–0.98) (Figure 4C).

In PURSUIT and ACT1, the associations between inflammatory fibroblast signature scores and clinical response were also generally negative in patients receiving active treatment, although the estimates were less precise than those obtained in UNIFI. Negative associations were also observed in the placebo arms, with considerable uncertainty due to the smaller number of patients and outcome events (Figure 4D–E). Baseline score distributions by outcome are shown in Supplementary Figure S4.

To formally investigate whether the associations differed between treatment arms, we calculated signature-by-treatment interaction odds ratios. For iFib-25, these were 0.88 for mucosal healing and 0.82 for clinical remission in UNIFI, 0.97 for clinical response in PURSUIT and 0.59 for clinical response in ACT1.

None of the unadjusted signature-by-treatment interactions reached statistical significance after correction for multiple testing (Supplementary Table T4).

We therefore examined whether accounting for clinical and molecular inflammation and their potentially different associations with outcome across treatment arms altered the estimated interactions.

### Estimated treatment interactions after adjustment for clinical and molecular inflammation

In UNIFI (ustekinumab), adjustment for the Mayo score attenuated the negative associations between iFib-25 and mucosal healing in both treatment arms. The interaction odds ratio changed from 0.88 in M0 to 0.99 in M1. Allowing the association between the Mayo score and outcome to differ between treatment arms had little further influence on the estimated iFib-25 interaction (M2, OR 0.97). Thus, although iFib-25 was correlated with the Mayo score, accounting for clinical disease severity did not reveal a more pronounced association between iFib-25 and outcome in patients receiving ustekinumab than in patients receiving placebo.

We subsequently included the molecular inflammation score. Rather than further attenuating the negative associations between iFib-25 and mucosal healing, inclusion of molecular inflammation strengthened these associations in both treatment arms (M3). However, the estimated iFib-25 interaction remained largely unchanged (OR 0.96, 95% CI 0.42–2.20).

In M3, molecular inflammation was assumed to have the same association with clinical outcome on the log-odds scale in both treatment arms. In M4, we allowed this association to differ between patients receiving ustekinumab and those receiving placebo by including an inflammation-by-treatment interaction.

This resulted in a different pattern of associations. The negative association between iFib-25 and mucosal healing became more pronounced in the ustekinumab arm, with the odds ratio decreasing from 0.34 to 0.28, whereas the association in the placebo arm became less pronounced, with the odds ratio increasing from 0.36 to 0.49. Consequently, the estimated iFib-25 interaction odds ratio decreased from 0.96 in M3 to 0.57 in M4 (95% CI 0.22–1.46) (Figure 5B–C).

**Figure 5.**
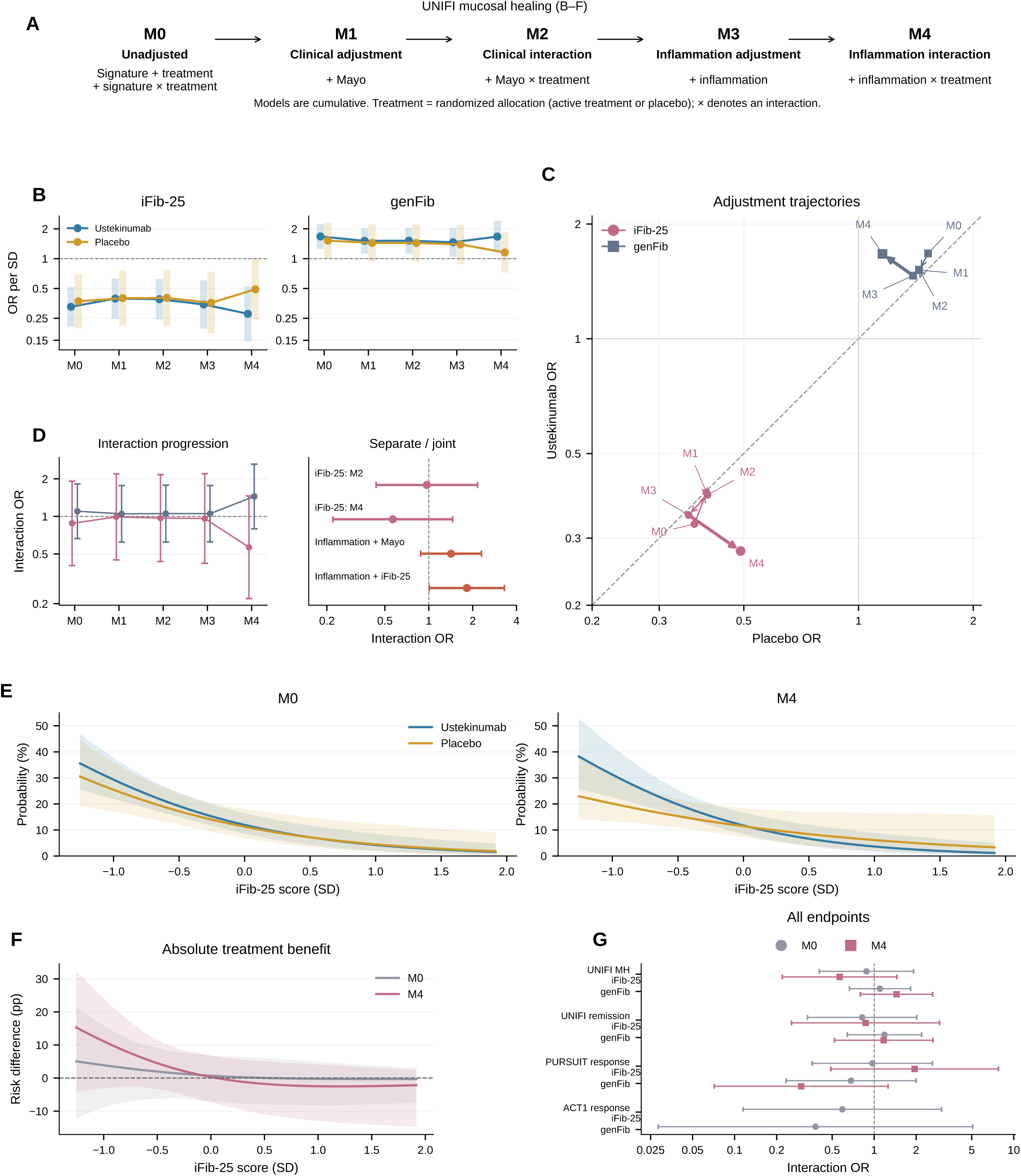
Sequential adjustment and estimated treatment interactions. A, Cumulative M0–M4 logistic model specifications; treatment denotes randomized allocation. B, Arm-specific odds ratios per baseline-cohort standard deviation for iFib-25 and genFib across models for UNIFI mucosal healing; shaded intervals indicate nominal 95% Wald confidence intervals. C, Corresponding trajectories in the plane of placebo and ustekinumab odds ratios; the equality diagonal denotes identical arm-specific odds ratios. D, Interaction odds ratios across models for iFib-25 and genFib, and separate versus joint iFib-25 and molecular inflammation interaction estimates (iFib-25 M2/M4; inflammation with Mayo and its treatment interaction, with or without iFib-25 and its treatment interaction). E, Marginally standardized probabilities for iFib-25 in M0 and M4. F, Active-minus-placebo standardized probability differences in percentage points. Curves cover the central 90% of the score distribution; pointwise 95% uncertainty intervals are obtained from 4,000 paired parametric coefficient draws. G, Interaction estimates for iFib-25 and genFib across four endpoints, comparing M0 and M4 where available (ACT1 M0 only). Modelled contrasts are not observed effects within randomized biomarker-defined subgroups. MH, mucosal healing; pp, percentage points.

In contrast, genFib showed a shift in the opposite direction. Its interaction odds ratio increased from 1.05 in M3 to 1.44 in M4 (95% CI 0.80–2.62). Thus, allowing molecular inflammation to interact with treatment resulted in a greater separation of the estimated arm-specific associations for both transcriptional programmes, but in opposite directions.

To further investigate these observations, we examined the estimated interaction between molecular inflammation and treatment. When molecular inflammation was included without iFib-25, its interaction odds ratio was 1.42 after accounting for clinical disease severity and its interaction with treatment. When both iFib-25 and molecular inflammation were included in the same model, their estimated interactions shifted in opposite directions: the interaction odds ratio for molecular inflammation increased to 1.83 (95% CI 1.01–3.30), whereas that for iFib-25 decreased from 0.97 to 0.57 (Figure 5D).

Similar changes were observed when iFib-10 and Li-5 were used instead of iFib-25, with interaction odds ratios decreasing from 1.00 to 0.60 and from 0.71 to 0.49, respectively, upon inclusion of the molecular inflammation-by-treatment interaction. The findings were also comparable when the original 20-gene inflammation score was used (Supplementary Figures S5 and S6; Supplementary Table T5).

The inflammatory fibroblast interaction confidence intervals remained wide and included 1.

### Associations on the absolute probability scale

In the unadjusted model, the predicted probabilities of mucosal healing decreased with increasing iFib-25 scores in both treatment arms, with relatively small differences between active treatment and placebo across the score distribution (Figure 5E). At the 25th percentile of the iFib-25 distribution, the predicted probabilities were 23.7% for ustekinumab and 20.9% for placebo, corresponding to an absolute difference of 2.8 percentage points.

In M4, the estimated difference at the same percentile increased to 7.4 percentage points, with predicted probabilities of 24.9% for ustekinumab and 17.5% for placebo. Conversely, at the 75th percentile, the estimated difference changed from approximately zero in M0 to -1.8 percentage points in M4.

Thus, the introduction of the molecular inflammation-by-treatment interaction resulted in a more pronounced decrease in estimated absolute treatment benefit with increasing iFib-25 scores. However, the uncertainty around these estimates was considerable. In M4, the 95% uncertainty intervals for the absolute differences were -2.5 to 16.6 percentage points at the 25th percentile and -11.1 to 5.0 percentage points at the 75th percentile (Figure 5F). Extended probability and absolute probability difference analyses for iFib-25 are shown in Supplementary Figures S7a and S7b, respectively. Corresponding numerical estimates for iFib-10 and Li-5 are provided in Supplementary Table T6.

### Comparison across clinical outcomes and treatment cohorts

The changes observed for mucosal healing in UNIFI were not consistently observed for the other clinical outcomes. For clinical remission in UNIFI, the iFib-25 interaction odds ratio remained relatively similar between M0 (OR 0.82) and M4 (OR 0.87, 95% CI 0.26–2.94). In PURSUIT, the estimated interaction shifted in the opposite direction, increasing from 0.97 in M0 to 1.95 in M4 (95% CI 0.49–7.76). Adjustment for clinical disease severity could not be performed in ACT1 (Figure 5G and Supplementary Figure S5).

### Relationship with other molecular programmes associated with treatment outcome

In UNIFI, most of the investigated inflammation-associated programmes were negatively associated with mucosal healing in both treatment arms. These included stromal, myeloid and neutrophil-associated programmes, as well as transcriptional programmes associated with several cytokine signalling pathways. In contrast, both genFib and epithelial differentiation signatures were positively associated with mucosal healing in both treatment arms (Figure 6A).

**Figure 6.**
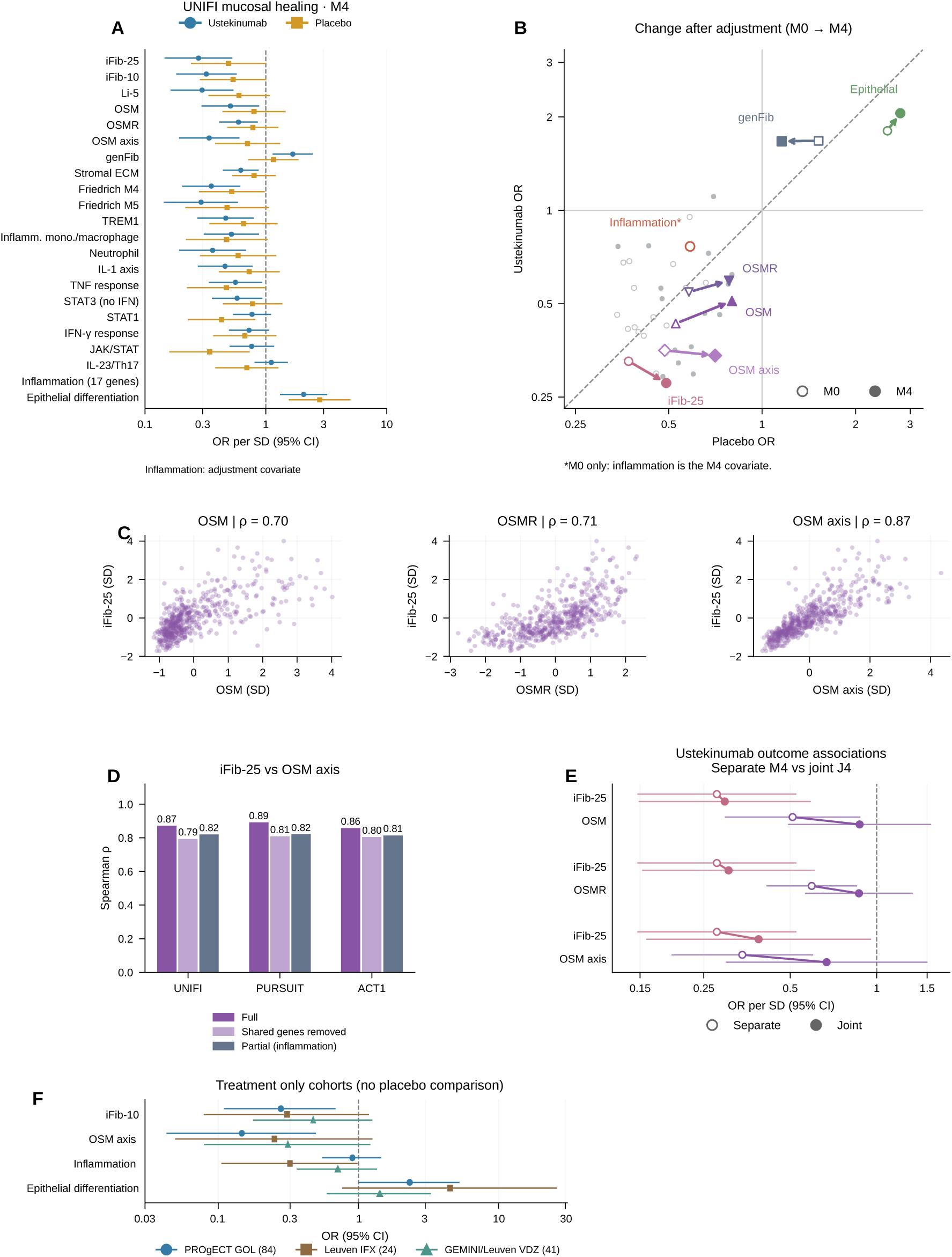
Comparative molecular programmes and OSM-related measurements. A, Arm-specific M4 odds ratios and nominal 95% Wald confidence intervals for the UNIFI mucosal healing endpoint across 22 molecular definitions; the inflammation score is the adjustment covariate and has no M4 estimate. B, M0 to M4 trajectories in the placebo–ustekinumab odds ratio plane; open symbols denote M0 and filled symbols M4; inflammation is displayed at M0 only. C, Patient-level baseline UNIFI scatterplots of iFib-25 against OSM, OSMR and the composite OSM programme with Spearman coefficients. D, Full-score, shared-gene-removed and partial Spearman correlations for iFib-25 and the composite OSM programme in the three cohorts. Shared-gene removal and adjustment for inflammation are separate sensitivity analyses. E, Ustekinumab-arm associations in corresponding separate M4 and joint J4 models for iFib-25 paired with each OSM-related measurement, with nominal 95% Wald intervals. F, Historical treated-only Firth logistic regression estimates for PROgECT golimumab, Leuven infliximab and GEMINI/Leuven vedolizumab, adjusted for the historical 20-gene inflammation score except when it is itself the predictor. Historical endpoint definitions and visits differ between cohorts. The composite OSM programme is not a validated measure of pathway activity.

Changes in estimated interactions following adjustment differed across programmes (Figure 6B). OSM-related programmes showed shifts in the same direction as iFib-25, whereas genFib showed the opposite pattern.

For mucosal healing in UNIFI, the interaction odds ratios in M4 were 0.64 (95% CI 0.29–1.42) for OSM, 0.76 (95% CI 0.42–1.38) for OSMR and 0.48 (95% CI 0.21–1.10) for the composite OSM programme, compared with 0.57 (95% CI 0.22–1.46) for iFib-25. None of the investigated molecular programmes showed a statistically significant treatment interaction after correction for multiple testing. The complete model progression for each molecular measurement and clinical outcome is provided in Supplementary Table T7.

### Relationship between inflammatory fibroblast-associated transcription and OSM

Expression of OSM and OSMR correlated strongly with iFib-25 in all three cohorts. In UNIFI, the correlations were 0.70 for OSM and 0.71 for OSMR, with a higher correlation of 0.87 for the composite OSM programme (Figure 6C). Comparable correlations were observed in PURSUIT and ACT1 (Supplementary Figure S8).

Part of the correlation between iFib-25 and the composite OSM programme could be attributable to the inclusion of IL11 and IL13RA2 in both signatures. However, removal of these two genes from both signatures resulted in only a modest reduction in their correlation, from 0.87 to 0.79 in UNIFI, from 0.89 to 0.81 in PURSUIT and from 0.86 to 0.80 in ACT1.

As both programmes were also correlated with molecular inflammation, we additionally investigated their relationship after accounting for the molecular inflammation score. The partial correlations between iFib-25 and the composite OSM programme remained high in all three cohorts (UNIFI, r = 0.82; PURSUIT, r = 0.82; ACT1, r = 0.81). Positive partial correlations were also observed for OSM and OSMR individually, although these were generally weaker than those for the composite programme (Figure 6D; Supplementary Table T8).

### Associations with clinical outcome following mutual adjustment

For mucosal healing in patients receiving ustekinumab, the odds ratio for OSM increased from 0.51 to 0.87 (95% CI 0.49–1.54) upon inclusion of iFib-25 in the fully adjusted model. The odds ratio for iFib-25, in contrast, changed only modestly, from 0.28 to 0.30 (95% CI 0.15–0.59).

A similar pattern was observed for OSMR. Its odds ratio increased from 0.59 to 0.87 (95% CI 0.57–1.33) upon inclusion of iFib-25, whereas the odds ratio for iFib-25 changed from 0.28 to 0.30 (95% CI 0.15–0.61).

Mutual adjustment of iFib-25 and the composite OSM programme resulted in more pronounced changes in both estimates. The odds ratio for the composite OSM programme increased from 0.34 to 0.67 (95% CI 0.30–1.50), whereas that for iFib-25 increased from 0.28 to 0.39 (95% CI 0.16–0.95) (Figure 6E).

The consequences of mutual adjustment were particularly apparent when comparing the estimated treatment interactions. When iFib-25 and the composite OSM programme were included simultaneously, the interaction odds ratio for iFib-25 increased from 0.57 to 1.37, whereas that for the composite OSM programme decreased from 0.48 to 0.34. However, the confidence intervals around both estimates were wide (95% CI 0.32–5.78 and 0.09–1.24, respectively).

iFib-25 associations in the ustekinumab arm were largely retained after adjustment for individual OSM-related genes, whereas OSM and OSMR associations were attenuated. Joint models, particularly those with the composite programme, had wider intervals.

The complete arm-specific and interaction estimates, including those for the other clinical outcomes, are provided in Supplementary Table T9.

### Associations in additional treatment cohorts

We examined three previously published treated-only cohorts receiving golimumab, infliximab or vedolizumab; treatment response was defined and assessed at different time points across these cohorts.

After adjustment for the historical molecular inflammation score, the associations of both the literature-informed inflammatory fibroblast signature (iFib-10) and the composite OSM programme with favourable clinical outcome were negative in all three cohorts. For the inflammatory fibroblast signature, the corresponding odds ratios were 0.27 (95% CI 0.11–0.68) in PROgECT, 0.31 (95% CI 0.08–1.18) in the infliximab cohort and 0.47 (95% CI 0.18–1.24) in the vedolizumab cohort. The epithelial differentiation programme showed associations in the opposite direction in all three cohorts, although several of the estimates were imprecise (Figure 6F and Supplementary Table T10).

These historical associations cannot distinguish prognosis from treatment-specific associations without placebo comparisons.

### Exploratory associations of individual genes with clinical outcome

To investigate whether the associations observed for the inflammatory fibroblast signatures were particularly pronounced for individual constituent genes, we examined the associations of 45 measurable genes with clinical outcome using the same regression framework.

Although several individual genes were associated with outcome within the active-treatment or placebo arms, none of the estimated gene-by-treatment interactions reached statistical significance after correction for multiple testing. The complete results of these exploratory analyses are provided in Supplementary Table T13.

### Previous anti-TNF exposure and longitudinal changes in mucosal transcription

Of the 550 patients included in UNIFI (ustekinumab), 281 had previously received anti-TNF therapy and 269 had not. Median iFib-25 scores were higher in previously exposed patients, with a difference of 0.27 baseline-cohort standard deviations. Similar differences were observed for iFib-10 (0.37) and Li-5 (0.46). Whereas OSMR expression was higher in previously exposed patients, median OSM expression was almost identical in the two groups. Median genFib and epithelial differentiation scores were lower in previously exposed patients (Figure 7A; Supplementary Table T11).

**Figure 7.**
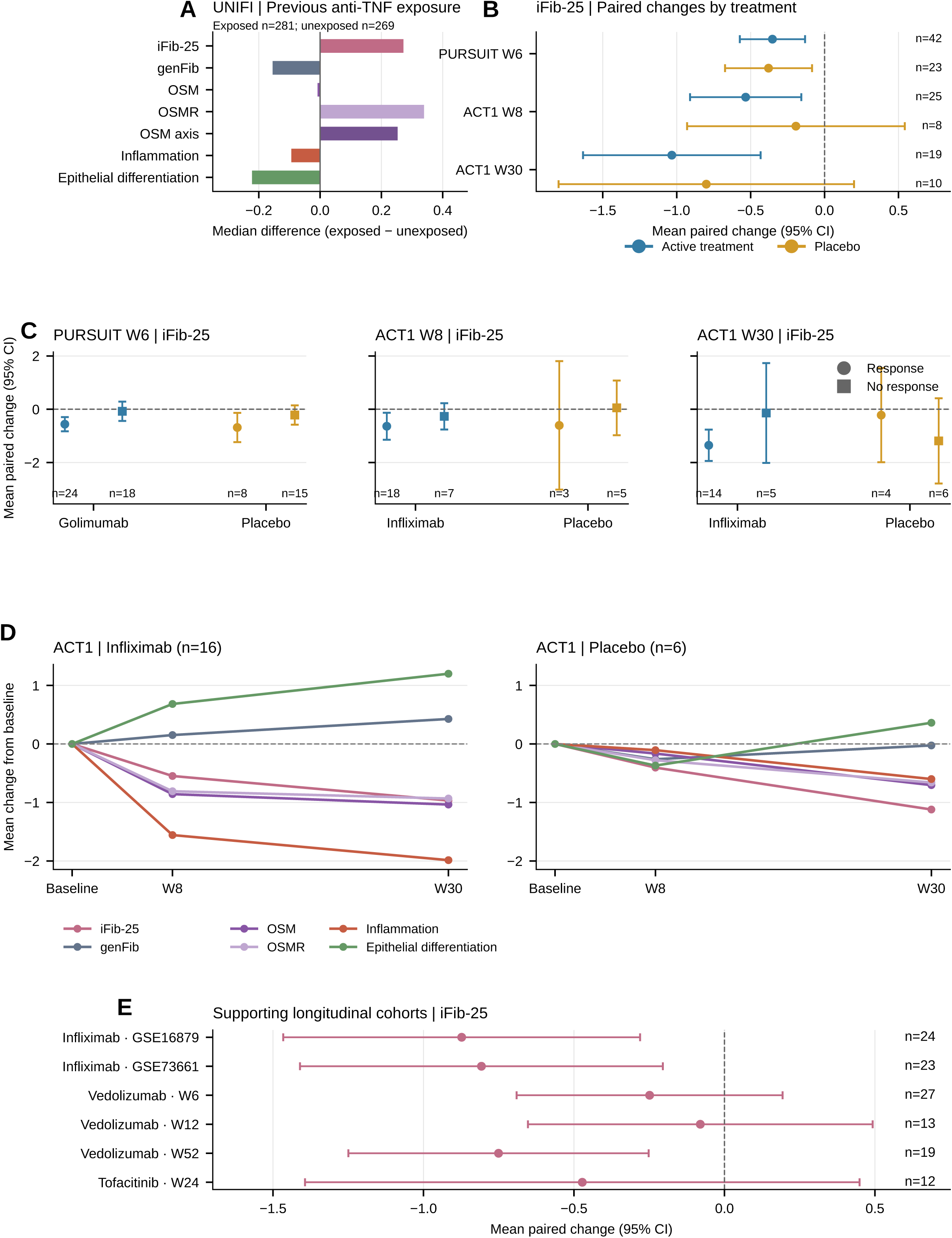
Previous anti-TNF exposure and longitudinal changes in mucosal transcription. A, Differences in median baseline scores (previously exposed minus unexposed) in UNIFI; exposure does not establish previous treatment failure. B, Mean paired iFib-25 changes and 95% Student-t intervals in PURSUIT and ACT1 visit-specific populations. C, Corresponding changes stratified by deposited clinical response at each visit and original randomized allocation. D, Mean changes from baseline in six programmes among ACT1 patients with all three visits (16 infliximab-assigned and six placebo-assigned); descriptive means without intervals. E, Mean paired iFib-25 changes and 95% Student-t intervals in supporting treated-only cohorts. Follow-up scores use frozen baseline normalization and signature standardization. Patient counts are shown. Groups in B–D refer to original randomized allocation; individual rescue and crossover timing was not verified for all follow-up biopsies. Treated-only cohorts do not establish treatment-specific effects or between-therapy differences.

These differences were observed despite comparable clinical disease severity, with a median Mayo score of 9 (IQR 8–10) in both groups. The median molecular inflammation score was also similar between the two groups. Thus, differences in inflammatory fibroblast-associated transcription between previously exposed and unexposed patients were not accompanied by corresponding differences in these measures of disease severity.

### Longitudinal changes in inflammatory fibroblast-associated transcription

Paired biopsies were evaluated using frozen baseline standardization. Groups refer to original randomized allocation; individual rescue or crossover timing was not verified for all samples.

In PURSUIT (golimumab), paired baseline and week 6 biopsies were available from 65 patients, of whom 42 received golimumab and 23 received placebo. iFib-25 scores decreased in both treatment arms, with mean changes of -0.35 (95% CI -0.57 to -0.13) in patients receiving golimumab and -0.38 (95% CI -0.67 to - 0.08) in patients receiving placebo. Consequently, the between-arm difference in mean change was small (0.03, 95% CI -0.33 to 0.39).

In ACT1 (infliximab), paired biopsies were available from 33 patients at week 8 and 29 patients at week 30. At week 8, the mean change in iFib-25 was -0.53 in the infliximab-assigned arm and -0.19 in the placebo-assigned arm. At week 30, the corresponding changes were -1.03 and -0.80. Although the reductions were numerically larger in patients assigned to infliximab, the between-arm differences remained uncertain at both time points (week 8: -0.34, 95% CI -1.12 to 0.44; week 30: -0.23, 95% CI -1.34 to 0.88) (Figure 7B). Individual paired trajectories are shown in Supplementary Figure S9.

### Relationship between longitudinal changes and clinical outcome

In PURSUIT, the reduction in iFib-25 was greater in golimumab-assigned responders than in non-responders (-0.56 versus -0.08). A similar pattern was observed in the placebo arm, with mean changes of -0.68 in responders and -0.22 in non-responders.

In ACT1, the reduction in iFib-25 was also greater in infliximab-assigned responders than in non-responders at week 8 (-0.64 versus -0.27) and week 30 (-1.35 versus -0.14). However, the corresponding observations in the placebo arm were less consistent. At week 30, a larger mean reduction in iFib-25 was observed in placebo-assigned non-responders than in responders (-1.19 versus -0.22). The number of patients contributing to these placebo subgroups was small, resulting in considerable uncertainty around the estimated changes (Figure 7C).

### Longitudinal trajectories of related molecular programmes

To avoid comparing different patient populations at successive time points, we restricted this analysis to the 22 patients in ACT1 with biopsies available at baseline, week 8 and week 30.

In the 16 patients assigned to infliximab, the largest reduction in the molecular inflammation score occurred between baseline and week 8 (-1.56), with a smaller additional reduction between weeks 8 and 30 (-0.43). Similar patterns were observed for OSM (-0.86 and -0.18) and OSMR (-0.81 and -0.12).

For iFib-25, the mean reductions were -0.55 between baseline and week 8 and -0.42 between weeks 8 and 30. Thus, whereas most of the reduction in OSM, OSMR and molecular inflammation occurred during the first eight weeks, a substantial proportion of the reduction in iFib-25 occurred during the subsequent follow-up period.

Both the epithelial differentiation and genFib scores increased during follow-up in the infliximab arm. In the six patients assigned to placebo, changes in the different molecular measurements were more heterogeneous and the estimates were considerably less precise (Figure 7D).

The limited time points and small paired population preclude conclusions about relative biological timing.

### Longitudinal changes in additional treatment cohorts

In two additional infliximab-treated cohorts, mean reductions in iFib-25 of -0.87 (95% CI -1.47 to -0.28; n = 24) and -0.81 (95% CI -1.41 to -0.20; n = 23) were observed after four to six weeks of treatment.

In patients receiving vedolizumab, the mean reductions were smaller at week 6 (-0.25, n = 27) and week 12 (-0.08, n = 13), with a larger reduction observed at week 52 (-0.75, 95% CI -1.25 to -0.25; n = 19). In patients receiving tofacitinib, the mean change at week 24 was -0.47 (95% CI -1.39 to 0.45; n = 12) (Figure 7E; Supplementary Table T12).

Taken together, the longitudinal observations complement the baseline analyses: inflammatory fibroblast-associated transcription was associated with outcome in placebo-treated patients and also decreased in placebo-allocated patients. Despite strong baseline correlations, iFib-25, OSM and molecular inflammation showed different descriptive trajectories. These findings distinguish molecular characteristics associated with clinical outcome, those that change during follow-up, and those that may identify differences in treatment benefit.

## Discussion

Inflammatory fibroblast-associated transcription was associated with unfavourable clinical outcomes in both active-treatment and placebo arms. These observations support a prognostic role for inflammatory fibroblast signatures, but do not establish that their associations with clinical outcome are exclusively prognostic. Our analyses show that estimated treatment interactions depend on how molecular inflammation and its relationship with treatment are accounted for. This distinction has implications beyond inflammatory fibroblasts, extending to the interpretation of molecular predictors of treatment response in IBD.

The concordance of signatures derived from single-cell studies and treatment outcome studies, even after removal of shared genes, suggests that different investigations have identified related mucosal transcriptional patterns rather than independent mechanisms of resistance.

The negative correlation with genFib is compatible with differences in fibroblast phenotypes or relative representation of cell populations. Neither score measures absolute cellular abundance, and bulk transcriptomics cannot distinguish these possibilities.

Friedrich et al. identified a mucosal inflammatory pathotype characterized by fibroblast activation, neutrophil infiltration and deep ulceration. In our analyses, conventional severity measures correlated only moderately with inflammatory fibroblast scores, whereas epithelial differentiation showed stronger correlations and provided additional explanatory information [4].

Several explanations for this relationship can be considered. A reduction in epithelial representation in inflamed or ulcerated biopsies may result in a relative increase in stromal transcripts. Alternatively, epithelial injury and changes in fibroblast transcription may represent related responses to the same inflammatory processes. A more direct biological relationship between inflammatory fibroblasts and epithelial differentiation is also conceivable. Our analyses cannot distinguish between these explanations. Nevertheless, the stronger correlation with epithelial differentiation than with the investigated measures of inflammation suggests that inflammatory fibroblast-associated transcription cannot be adequately characterized by clinical disease severity alone.

Adjustment for Mayo score did not substantially alter estimated differences in outcome associations between arms. Thus correlation with clinical severity does not imply that clinical severity accounts for the estimated outcome associations.

While this manuscript was being prepared, Huang et al. reported similar observations using an alternative inflammatory fibroblast signature and publicly available transcriptomic data from placebo-controlled trials. Their findings, like our unadjusted analyses, support a prognostic interpretation of inflammatory fibroblast-associated transcription without providing convincing evidence of a treatment-specific association. As the two studies use overlapping trial datasets, these observations should not be considered independent clinical validation. Nevertheless, the convergence of findings obtained using different signature definitions and analytical approaches provides further evidence that the association with unfavourable clinical outcome is not restricted to patients receiving active treatment. Their reported per-trial interaction model included the signature, randomized treatment, their interaction and INFLAM6 as an adjustment covariate. Our sequential analyses additionally allowed molecular inflammation to interact with treatment. This distinction concerns model specification; it does not establish that either signature has a treatment-specific effect [21].

The interpretation of these associations becomes more complicated when molecular inflammation is taken into account. Inflammation may be associated with an unfavourable clinical outcome in the absence of treatment, while at the same time influencing the benefit derived from an anti-inflammatory treatment. These two relationships are not mutually exclusive. Indeed, patients with a particularly unfavourable prognosis without treatment may have more to gain from treatment. When investigating molecular characteristics associated with inflammation, it is therefore important to consider not only the relationship between inflammation and clinical outcome but also whether this relationship differs between treatment arms.

The sequential models illustrate this distinction: conventional adjustment for molecular inflammation strengthened negative iFib-25 associations in both UNIFI arms without materially changing the interaction estimate. Allowing the inflammation slope to differ between arms changed that estimate for mucosal healing.

Of particular interest was the direction in which the estimated interactions changed. When molecular inflammation and inflammatory fibroblast-associated transcription were considered separately, their interaction odds ratios were relatively close to 1. When included simultaneously, with both measurements allowed to interact with treatment, their estimated interactions shifted in opposite directions. One possible interpretation is that the two molecular measurements contain overlapping information about mucosal inflammation but differ in their conditional relationships with clinical outcome. When considered separately, these relationships may be less apparent. However, the changes in the estimates may also reflect statistical properties of models containing correlated predictors, and should not be interpreted as evidence that the two molecular programmes exert opposing biological effects.

Importantly, these observations were not consistent across the investigated clinical outcomes. Whereas the estimated inflammatory fibroblast-by-treatment interaction for mucosal healing in UNIFI shifted towards a more negative association in the active-treatment arm relative to placebo, the corresponding change was small for clinical remission in the same cohort and in the opposite direction in PURSUIT. Furthermore, the confidence intervals around the estimated inflammatory fibroblast-by-treatment interactions remained wide. The principal implication of these analyses is therefore not that adjustment for molecular inflammation reveals a treatment-specific resistance mechanism, but that conclusions regarding treatment specificity may depend on how related molecular measurements and their interactions with treatment are incorporated into the analysis.

This issue extends to other molecular predictors of response to anti-inflammatory therapies. If an adjustment variable itself modifies treatment benefit on the modelled scale, inclusion of its main effect alone does not address that possibility.

A further consideration is the scale on which treatment benefit is evaluated. While an interaction between a molecular measurement and treatment in a logistic regression model describes a difference in associations on the log-odds scale, it does not directly describe how much the absolute probability of a favourable outcome changes with treatment. For clinical decision-making, the latter may be of greater relevance. In our analyses, the changes in estimated interactions following adjustment for molecular inflammation were accompanied by changes in the relationship between inflammatory fibroblast scores and estimated absolute treatment benefit. However, the considerable uncertainty surrounding these estimates precludes the identification of clinically meaningful thresholds for treatment selection. Reporting associations on both scales may nevertheless facilitate the interpretation of molecular predictors of treatment outcome.

The difficulty of distinguishing the contributions of related molecular programmes was also apparent in our analyses of OSM. The strong correlations between inflammatory fibroblast-associated transcription and OSM-related measurements persisted after removal of shared genes and after accounting for molecular inflammation. These observations are consistent with experimental studies describing interactions between OSM-producing immune cells and OSM-responsive stromal cells. However, despite the strong correlations, the molecular measurements did not behave identically when included simultaneously in regression models. The association between inflammatory fibroblast-associated transcription and mucosal healing in ustekinumab-treated patients was largely retained following adjustment for OSM or OSMR individually, whereas the corresponding associations for OSM and OSMR were attenuated [2, 3].

It would be tempting to interpret this observation in the context of a biological pathway in which OSM induces an inflammatory fibroblast phenotype that subsequently contributes to non-response to treatment. However, the attenuation of a regression coefficient following adjustment for another molecular measurement does not establish such a sequence. Differences in the cellular origin, measurement precision and biological processes captured by the respective molecular measurements may all contribute to the observed pattern. Furthermore, mutual adjustment of inflammatory fibroblast-associated transcription and the composite OSM programme resulted in considerably less precise estimates, illustrating the limitations of attempting to distinguish the contributions of highly correlated molecular programmes using bulk transcriptomic data.

Rather than identifying one of these molecular measurements as the principal determinant of treatment outcome, our findings raise the question of how many of the molecular predictors of non-response described in IBD provide information that is genuinely distinct from that provided by other predictors. The identification of multiple molecular characteristics associated with non-response does not necessarily imply the existence of multiple mechanisms of treatment resistance. Several of these characteristics may describe related aspects of the same mucosal tissue state.

The relationship between inflammatory fibroblast-associated transcription and previous treatment exposure provides a further indication that these molecular measurements capture characteristics of the mucosa that are not adequately represented by conventional measures of disease severity. Patients previously exposed to anti-TNF therapy had higher inflammatory fibroblast signature scores despite similar clinical and molecular inflammation scores. Of interest, previous anti-TNF exposure was associated with higher expression of OSMR but not OSM. Whether these differences reflect a different mucosal state before initiation of anti-TNF therapy, changes during treatment or differences in disease duration and progression cannot be established from the available data. Nevertheless, these observations warrant consideration of previous treatment exposure when comparing molecular predictors of clinical outcome between patient populations.

Reductions in inflammatory fibroblast scores were observed across therapies and in placebo-allocated patients. Changes during active treatment therefore do not necessarily indicate direct targeting of the biological processes represented by the signature.

Although inflammatory fibroblast-associated transcription, OSM and molecular inflammation were strongly correlated at baseline, their longitudinal trajectories were not identical. In infliximab-treated patients with biopsies available at all three time points, most of the reduction in OSM, OSMR and molecular inflammation occurred during the first eight weeks, whereas a substantial reduction in inflammatory fibroblast-associated transcription was also observed between weeks 8 and 30. One possible explanation is that transcriptional changes in the stromal compartment persist beyond changes in inflammatory cytokine expression. This would be compatible with a more prolonged process of stromal remodelling. However, the limited number of patients and available time points, as well as differences in the molecular measurements themselves, preclude conclusions regarding the temporal sequence of these processes.

The principal strength is the use of randomized placebo-controlled transcriptomic data, complemented by multiple signature definitions and paired biopsies. Our objective was interpretation of associations, rather than optimization of a predictive classifier.

Several limitations should be considered. First, the three randomized trial cohorts differed considerably in size, with the majority of patients originating from UNIFI. The precision of the estimated treatment interactions was limited, particularly in PURSUIT and ACT1. Moreover, differences in therapies, clinical endpoints and assessment times complicate the comparison of findings between cohorts. The absence of consistent treatment interactions should therefore not be interpreted as evidence that such interactions do not exist. The transcriptomic subsets may not represent the parent trials. Paired biopsy availability may depend on post-randomization factors; individual rescue or crossover timing was not verified for all follow-up samples. Longitudinal contrasts by original allocation therefore do not necessarily estimate effects in the full randomized population.

Second, we relied on the clinical information available in the publicly deposited datasets. The difference in mucosal healing rates between the active-treatment and placebo arms in this transcriptomic population was small. As some of the most pronounced changes in estimated treatment interactions were observed for this endpoint, these findings require particular caution. The corresponding observations were not consistently reproduced using clinical remission in UNIFI or clinical response in PURSUIT. Furthermore, the available clinical and molecular measurements do not capture all aspects of disease severity, and residual differences in mucosal disease characteristics may remain relevant to the interpretation of the adjusted analyses. Historical treated-only outcomes were heterogeneous, and the vedolizumab endpoint used lexicographic rather than chronological visit selection.

Third, the molecular measurements were derived predominantly from bulk mucosal biopsies. Although the single-cell analyses provided information on the cellular distribution of the transcriptional programmes, they did not establish the extent to which differences in bulk signature scores reflect differences in cellular abundance or transcription within individual cell populations. Similarly, the inclusion of correlated molecular measurements in regression models does not allow their respective biological contributions to be separated. The estimated conditional associations depend on the molecular measurements selected and the assumptions underlying the regression models.

Finally, this study represents a secondary, exploratory analysis of existing datasets. Several of the investigated signatures were originally derived from treatment outcome data, and some were constructed using expression measurements from the trial cohorts themselves. Agreement between these signatures should therefore not be interpreted as independent clinical validation. Our findings require evaluation in independent placebo-controlled datasets, ideally with more detailed characterization of the mucosal tissue and sufficient numbers of patients to estimate treatment interactions with greater precision.

The implications of our findings for therapeutic decision-making depend on the purpose for which a molecular biomarker is intended. A molecular characteristic associated with an unfavourable clinical outcome across different treatments may be valuable for identifying patients who require closer monitoring or additional therapeutic interventions. However, its value for selecting one treatment over another depends on whether it provides information about differences in treatment benefit. These are distinct clinical applications, requiring different analytical approaches and study designs.

Inflammatory fibroblasts may contribute to intestinal inflammation and may ultimately represent a therapeutic target in IBD. However, their association with non-response to existing therapies does not in itself establish that they confer resistance to these therapies. Our findings illustrate why the biological relevance of a molecular programme, its association with clinical outcome and its ability to inform treatment selection should be evaluated as separate questions. Distinguishing between these questions is essential if molecular characterization of the intestinal mucosa is to translate into more rational treatment selection.

## Declarations

Author details, funding, competing interests, ethics review and final code availability identifier remain pending author verification. No study-wide ethical exemption is asserted.

## Data availability

Source datasets: GEO GSE206285, GSE92415, GSE23597, GSE212849, GSE16879, GSE73661, GSE245890, GSE214695 and GSE282122; Oxford annotated counts are available via Zenodo record 14007626. The analysis repository and archival DOI are pending release. Redistribution permissions remain to be confirmed.

