## Supplementary figures and images for "Disentangling prognostic and treatment-specific associations of inflammatory fibroblast programmes in ulcerative colitis"

### Supplementary figure S1

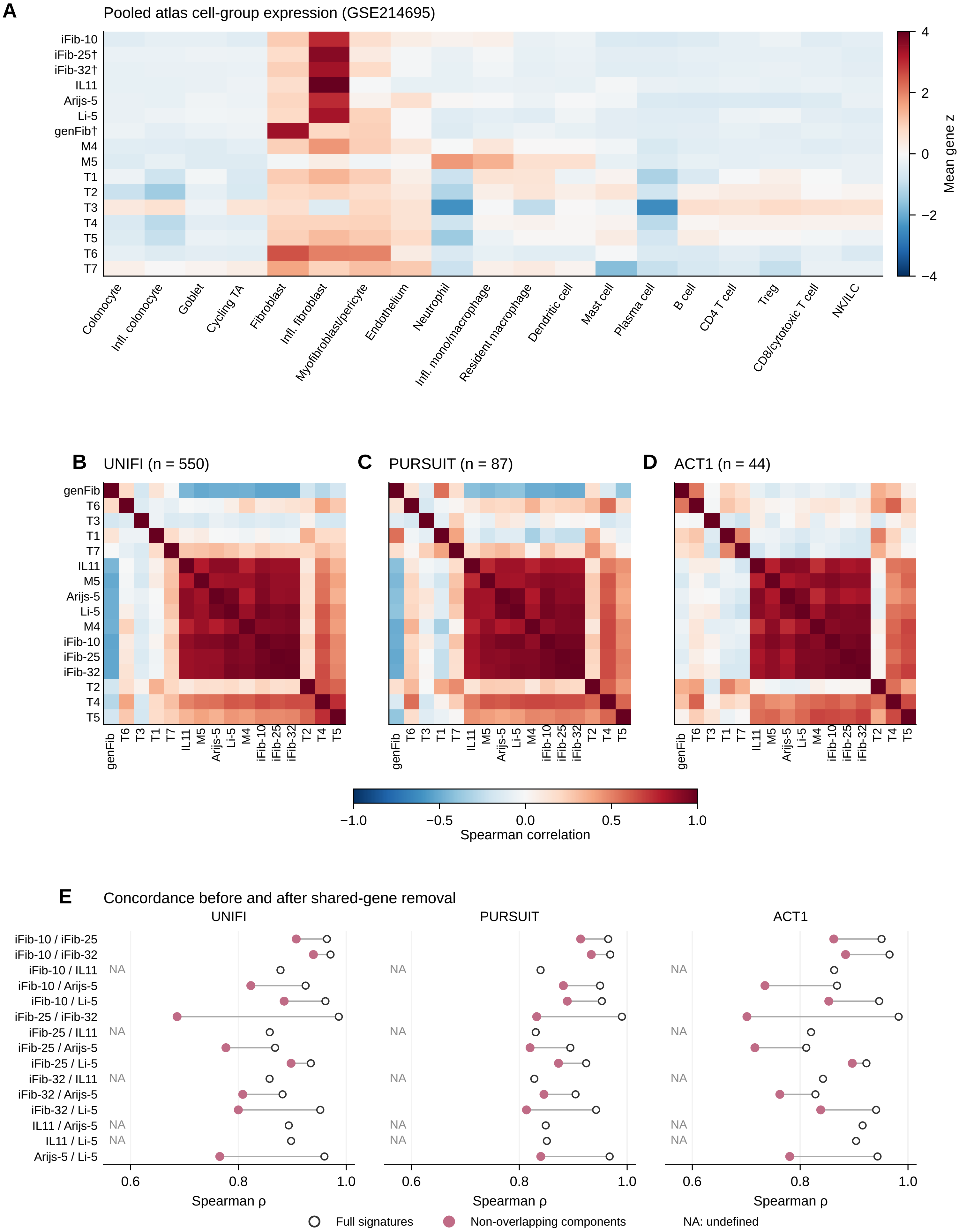

A
Pooled atlas cell-group expression (GSE214695)
iFib-10
iFib-25†
iFib-32†
IL11
Arijs-5
Li-5
genFib†
M4
M5
T1
T2
T3
T4
T5
T6
T7
Colonocyte
Infl. colonocyte
Goblet
Cycling TA
Fibroblast
Infl. fibroblast
Myofibroblast/pericyte
Endothelium
Neutrophil
Infl. mono/macrophage
Resident macrophage
Dendritic cell
Mast cell
Plasma cell
B cell
CD4 T cell
Treg
CD8/cytotoxic T cell
NK/ILC
4
2
0
−2
−4
Mean gene z
B
UNIFI (n = 550)
genFib
T6
T3
T1
T7
IL11
M5
Arijs-5
Li-5
M4
iFib-10
iFib-25
iFib-32
T2
T4
T5
genFib
T6
T3
T1
T7
IL11
M5
Arijs-5
Li-5
M4
iFib-10
iFib-25
iFib-32
T2
T4
T5
C
PURSUIT (n = 87)
genFib
T6
T3
T1
T7
IL11
M5
Arijs-5
Li-5
M4
iFib-10
iFib-25
iFib-32
T2
T4
T5
D
ACT1 (n = 44)
genFib
T6
T3
T1
T7
IL11
M5
Arijs-5
Li-5
M4
iFib-10
iFib-25
iFib-32
T2
T4
T5
−1.0
−0.5
0.0
0.5
1.0
Spearman correlation
E
Concordance before and after shared-gene removal
UNIFI
PURSUIT
ACT1
iFib-10 / iFib-25
iFib-10 / iFib-32
iFib-10 / IL11
iFib-10 / Arijs-5
iFib-10 / Li-5
iFib-25 / iFib-32
iFib-25 / IL11
iFib-25 / Arijs-5
iFib-25 / Li-5
iFib-32 / IL11
iFib-32 / Arijs-5
iFib-32 / Li-5
IL11 / Arijs-5
IL11 / Li-5
Arijs-5 / Li-5
NA
NA
NA
NA
NA
NA
NA
NA
NA
NA
NA
NA
NA
NA
NA
0.6
0.8
1.0
Spearman ρ
0.6
0.8
1.0
Spearman ρ
0.6
0.8
1.0
Spearman ρ
Full signatures
Non-overlapping components
NA: undefined

### Supplementary figure S2

**A** **CRP**

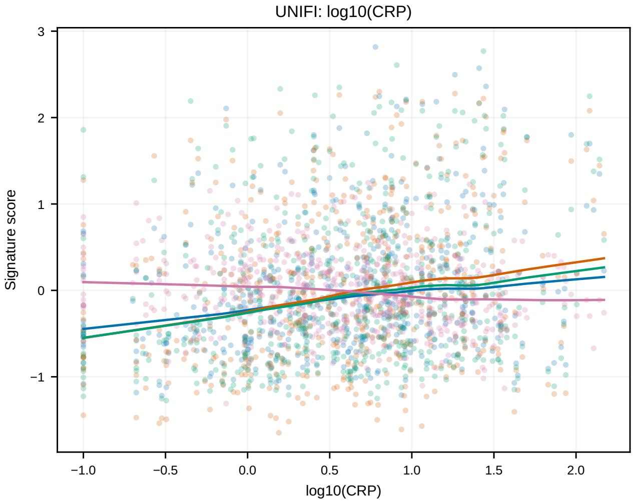


**B** **Faecal calprotectin**

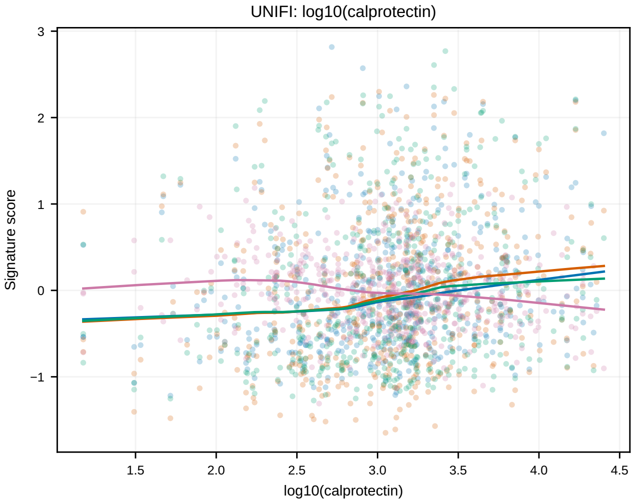


**C** **Molecular inflammation: descriptive trends**

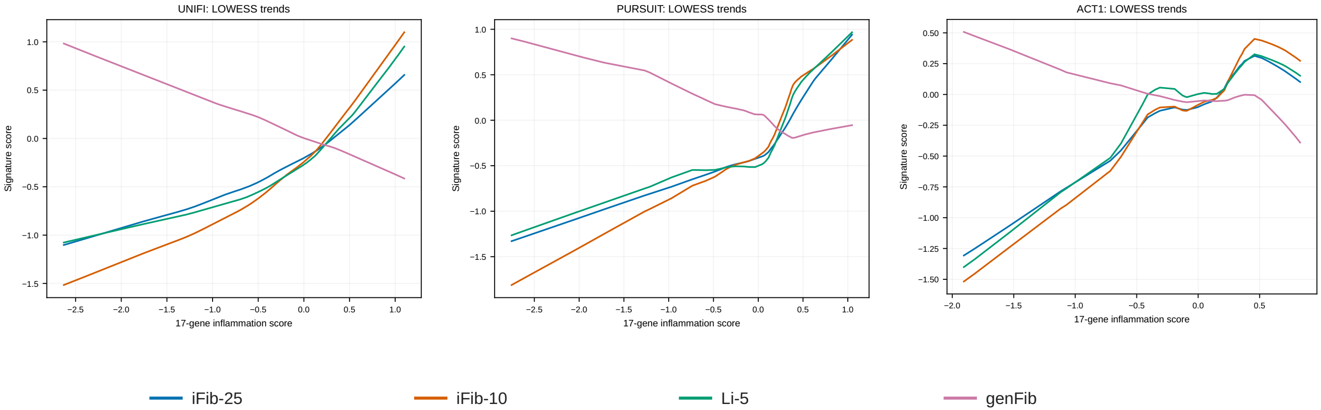

### Supplementary figure S4

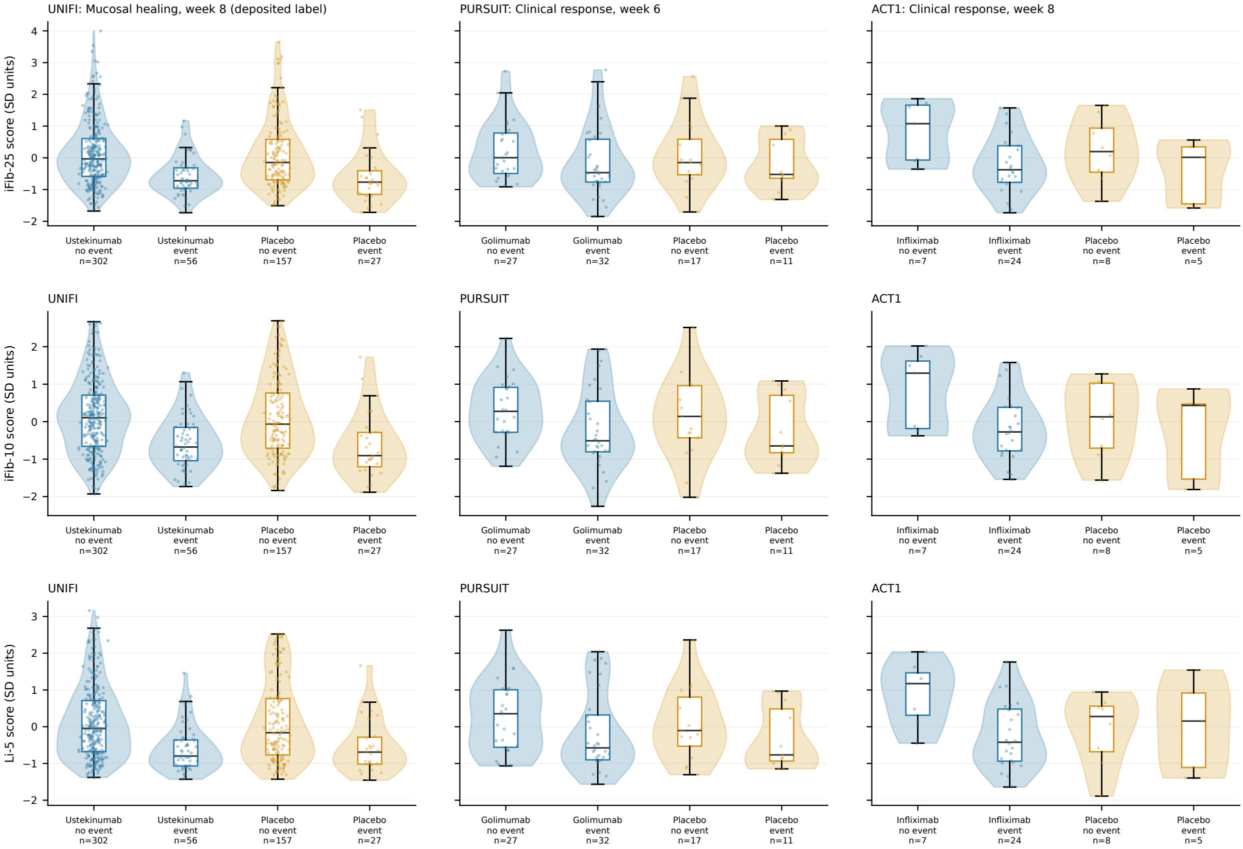

UNIFI: Mucosal healing, week 8 (deposited label)
iFib-25 score (SD units)
4
3
2
1
0
−1
−2
Ustekinumab no event n=302
Ustekinumab event n=56
Placebo no event n=157
Placebo event n=27
PURSUIT: Clinical response, week 6
Golimumab no event n=27
Golimumab event n=32
Placebo no event n=17
Placebo event n=11
ACT1: Clinical response, week 8
Infliximab no event n=7
Infliximab event n=24
Placebo no event n=8
Placebo event n=5
UNIFI
iFib-10 score (SD units)
2
1
0
−1
−2
Ustekinumab no event n=302
Ustekinumab event n=56
Placebo no event n=157
Placebo event n=27
PURSUIT
Golimumab no event n=27
Golimumab event n=32
Placebo no event n=17
Placebo event n=11
ACT1
Infliximab no event n=7
Infliximab event n=24
Placebo no event n=8
Placebo event n=5
UNIFI
Li-5 score (SD units)
3
2
1
0
−1
−2
Ustekinumab no event n=302
Ustekinumab event n=56
Placebo no event n=157
Placebo event n=27
PURSUIT
Golimumab no event n=27
Golimumab event n=32
Placebo no event n=17
Placebo event n=11
ACT1
Infliximab no event n=7
Infliximab event n=24
Placebo no event n=8
Placebo event n=5

### Supplementary figure S5

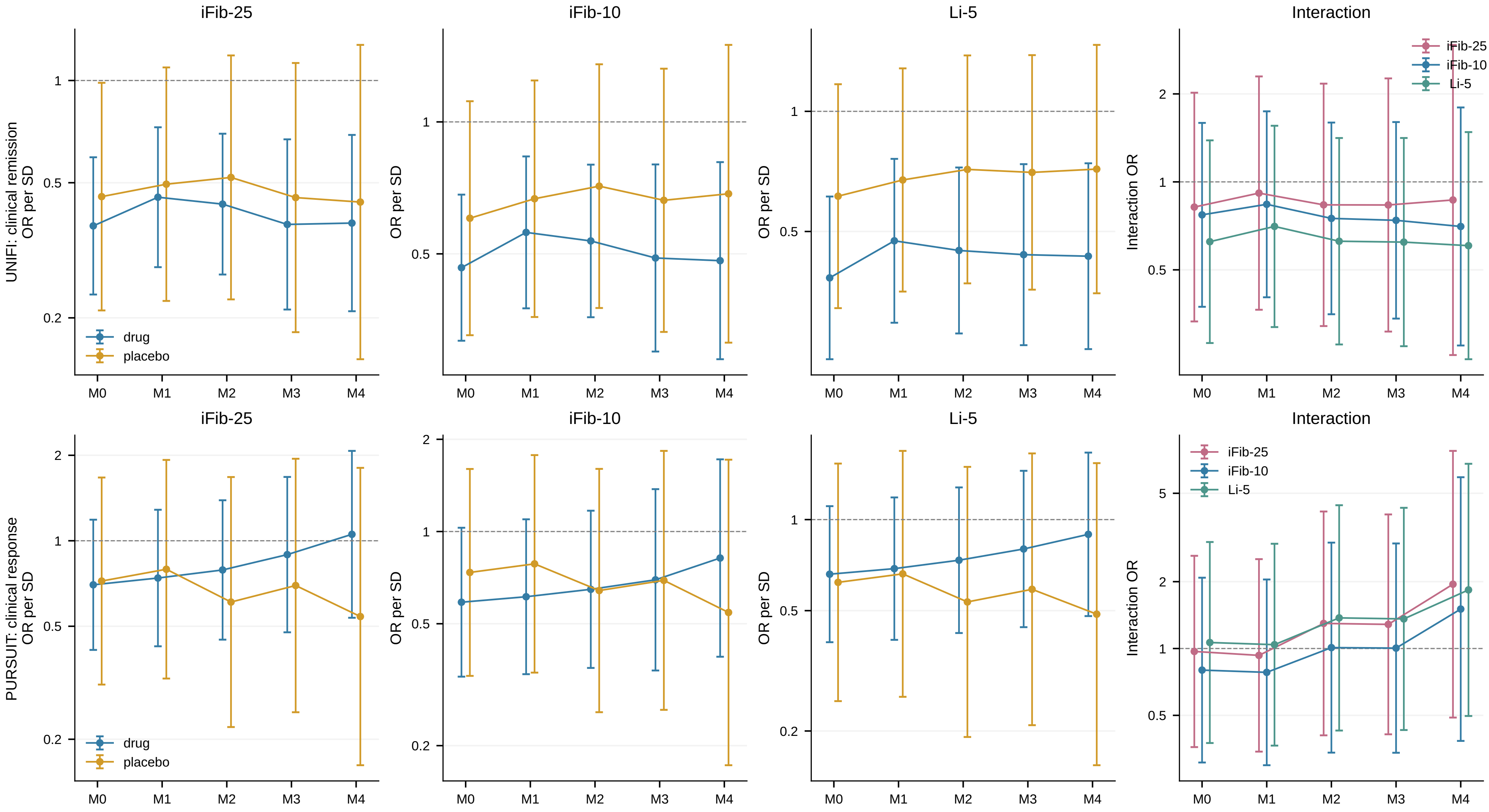

UNIFI: clinical remission
iFib-25
OR per SD
1
0.5
0.2
drug
placebo
M0 M1 M2 M3 M4
iFib-10
OR per SD
1
0.5
M0 M1 M2 M3 M4
Li-5
OR per SD
1
0.5
M0 M1 M2 M3 M4
Interaction
Interaction OR
2
1
0.5
iFib-25
iFib-10
Li-5
M0 M1 M2 M3 M4
PURSUIT: clinical response
iFib-25
OR per SD
2
1
0.5
0.2
drug
placebo
M0 M1 M2 M3 M4
iFib-10
OR per SD
2
1
0.5
0.2
M0 M1 M2 M3 M4
Li-5
OR per SD
1
0.5
0.2
M0 M1 M2 M3 M4
Interaction
Interaction OR
5
2
1
0.5
iFib-25
iFib-10
Li-5
M0 M1 M2 M3 M4

### Supplementary figure S6

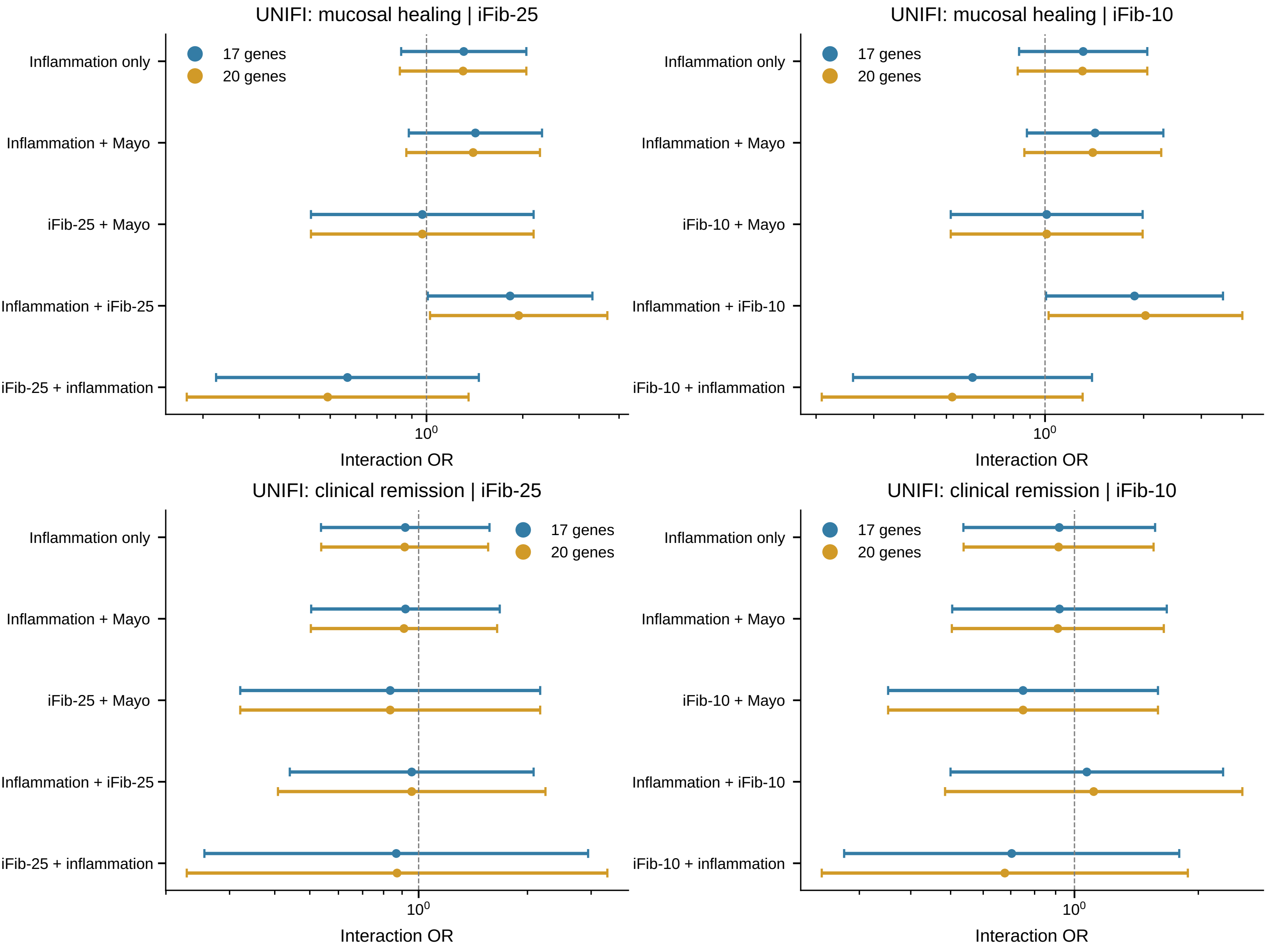

UNIFI: mucosal healing | iFib-25
17 genes
20 genes
Inflammation only
Inflammation + Mayo
iFib-25 + Mayo
Inflammation + iFib-25
iFib-25 + inflammation
$10^0$
Interaction OR

UNIFI: mucosal healing | iFib-10
17 genes
20 genes
Inflammation only
Inflammation + Mayo
iFib-10 + Mayo
Inflammation + iFib-10
iFib-10 + inflammation
$10^0$
Interaction OR

UNIFI: clinical remission | iFib-25
17 genes
20 genes
Inflammation only
Inflammation + Mayo
iFib-25 + Mayo
Inflammation + iFib-25
iFib-25 + inflammation
$10^0$
Interaction OR

UNIFI: clinical remission | iFib-10
17 genes
20 genes
Inflammation only
Inflammation + Mayo
iFib-10 + Mayo
Inflammation + iFib-10
iFib-10 + inflammation
$10^0$
Interaction OR

### Supplementary figure S7a

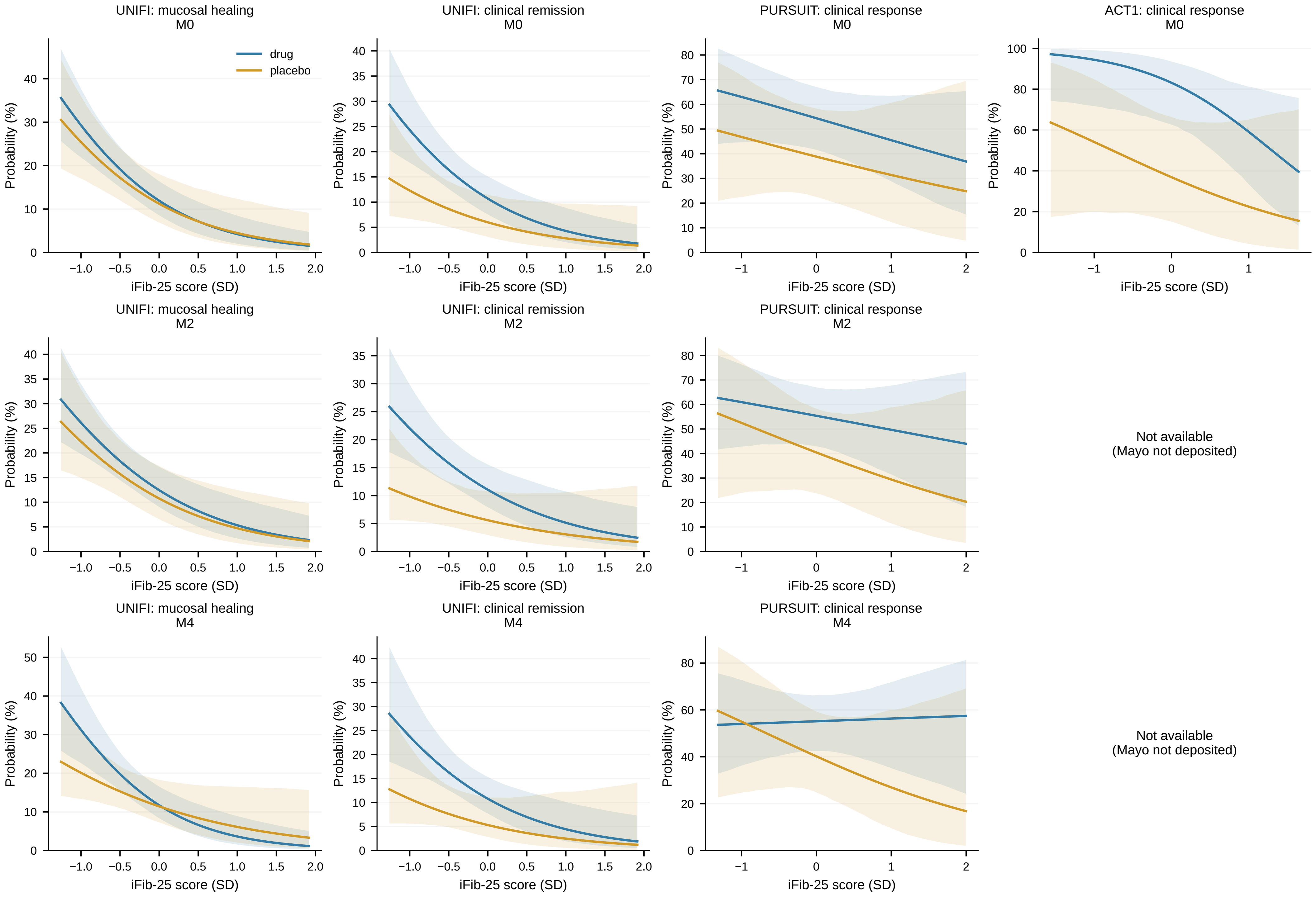

UNIFI: mucosal healing
M0
drug
placebo
Probability (%)
0 10 20 30 40
−1.0 −0.5 0.0 0.5 1.0 1.5 2.0
iFib-25 score (SD)
UNIFI: clinical remission
M0
Probability (%)
0 5 10 15 20 25 30 35 40
−1.0 −0.5 0.0 0.5 1.0 1.5 2.0
iFib-25 score (SD)
PURSUIT: clinical response
M0
Probability (%)
0 10 20 30 40 50 60 70 80
−1 0 1 2
iFib-25 score (SD)
ACT1: clinical response
M0
Probability (%)
0 20 40 60 80 100
−1 0 1
iFib-25 score (SD)
UNIFI: mucosal healing
M2
Probability (%)
0 5 10 15 20 25 30 35 40
−1.0 −0.5 0.0 0.5 1.0 1.5 2.0
iFib-25 score (SD)
UNIFI: clinical remission
M2
Probability (%)
0 5 10 15 20 25 30 35
−1.0 −0.5 0.0 0.5 1.0 1.5 2.0
iFib-25 score (SD)
PURSUIT: clinical response
M2
Probability (%)
0 10 20 30 40 50 60 70 80
−1 0 1 2
iFib-25 score (SD)
Not available
(Mayo not deposited)
UNIFI: mucosal healing
M4
Probability (%)
0 10 20 30 40 50
−1.0 −0.5 0.0 0.5 1.0 1.5 2.0
iFib-25 score (SD)
UNIFI: clinical remission
M4
Probability (%)
0 5 10 15 20 25 30 35 40
−1.0 −0.5 0.0 0.5 1.0 1.5 2.0
iFib-25 score (SD)
PURSUIT: clinical response
M4
Probability (%)
0 20 40 60 80
−1 0 1 2
iFib-25 score (SD)
Not available
(Mayo not deposited)

### Supplementary figure S7b

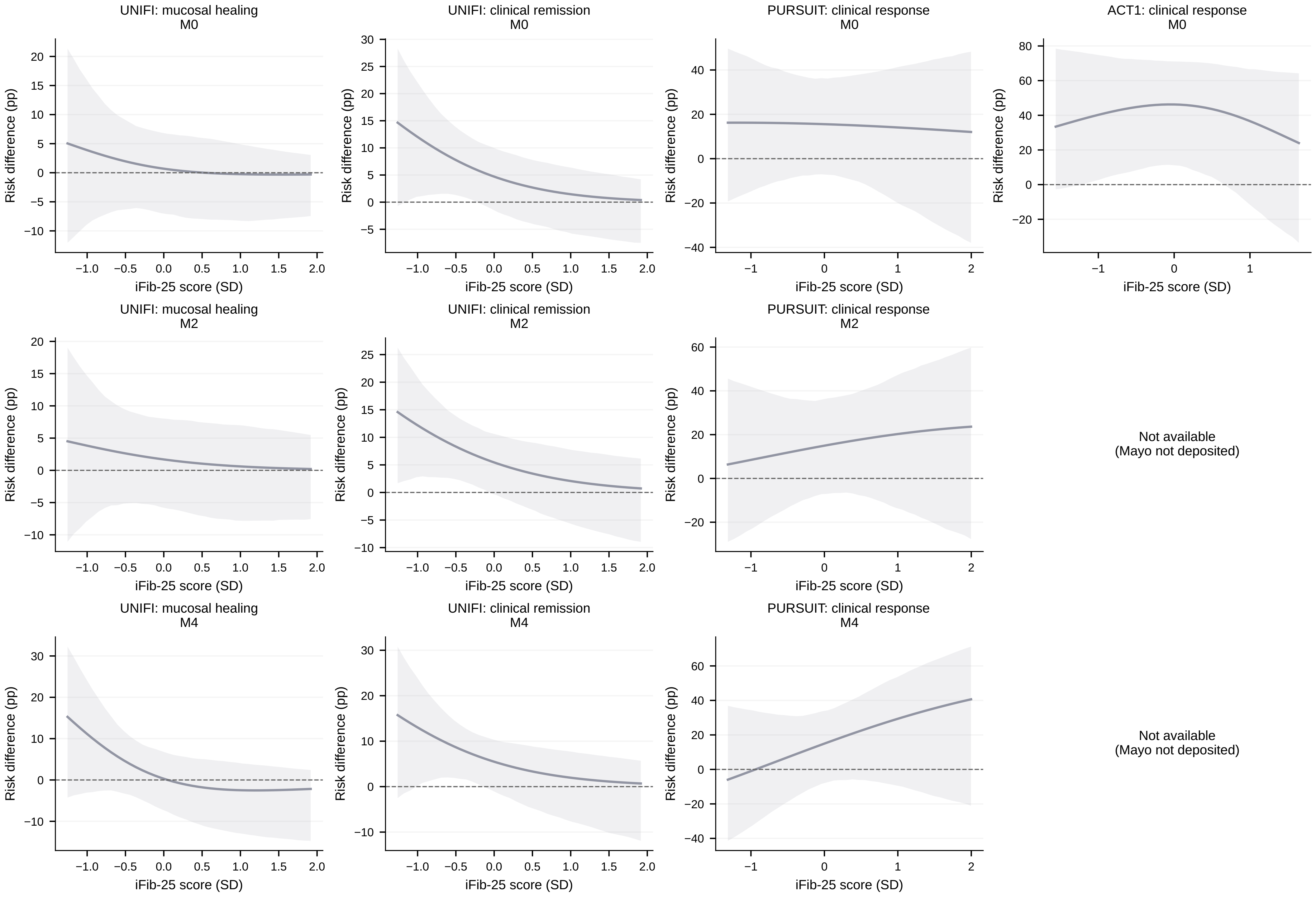

UNIFI: mucosal healing
M0
Risk difference (pp)
20
15
10
5
0
−5
−10
−1.0 −0.5 0.0 0.5 1.0 1.5 2.0
iFib-25 score (SD)
UNIFI: clinical remission
M0
Risk difference (pp)
30
25
20
15
10
5
0
−5
−1.0 −0.5 0.0 0.5 1.0 1.5 2.0
iFib-25 score (SD)
PURSUIT: clinical response
M0
Risk difference (pp)
40
20
0
−20
−40
−1 0 1 2
iFib-25 score (SD)
ACT1: clinical response
M0
Risk difference (pp)
80
60
40
20
0
−20
−1 0 1
iFib-25 score (SD)
UNIFI: mucosal healing
M2
Risk difference (pp)
20
15
10
5
0
−5
−10
−1.0 −0.5 0.0 0.5 1.0 1.5 2.0
iFib-25 score (SD)
UNIFI: clinical remission
M2
Risk difference (pp)
25
20
15
10
5
0
−5
−10
−1.0 −0.5 0.0 0.5 1.0 1.5 2.0
iFib-25 score (SD)
PURSUIT: clinical response
M2
Risk difference (pp)
60
40
20
0
−20
−1 0 1 2
iFib-25 score (SD)
Not available
(Mayo not deposited)
UNIFI: mucosal healing
M4
Risk difference (pp)
30
20
10
0
−10
−1.0 −0.5 0.0 0.5 1.0 1.5 2.0
iFib-25 score (SD)
UNIFI: clinical remission
M4
Risk difference (pp)
30
20
10
0
−10
−1.0 −0.5 0.0 0.5 1.0 1.5 2.0
iFib-25 score (SD)
PURSUIT: clinical response
M4
Risk difference (pp)
60
40
20
0
−20
−40
−1 0 1 2
iFib-25 score (SD)
Not available
(Mayo not deposited)

### Supplementary figure S8

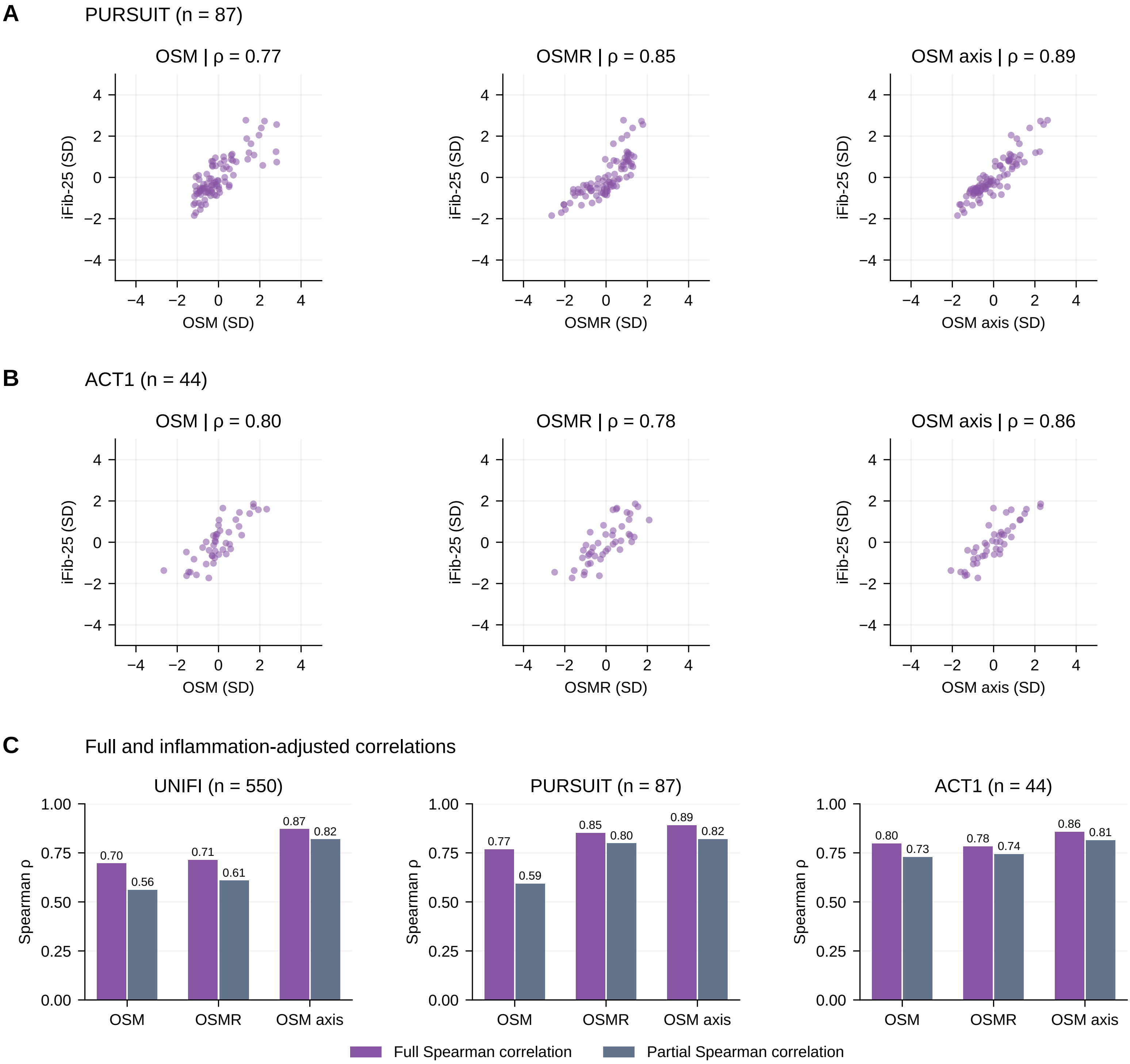

A
PURSUIT (n = 87)
OSM | ρ = 0.77
iFib-25 (SD)
−4 −2 0 2 4
OSM (SD)
OSMR | ρ = 0.85
iFib-25 (SD)
−4 −2 0 2 4
OSMR (SD)
OSM axis | ρ = 0.89
iFib-25 (SD)
−4 −2 0 2 4
OSM axis (SD)
B
ACT1 (n = 44)
OSM | ρ = 0.80
iFib-25 (SD)
−4 −2 0 2 4
OSM (SD)
OSMR | ρ = 0.78
iFib-25 (SD)
−4 −2 0 2 4
OSMR (SD)
OSM axis | ρ = 0.86
iFib-25 (SD)
−4 −2 0 2 4
OSM axis (SD)
C
Full and inflammation-adjusted correlations
UNIFI (n = 550)
Spearman ρ
0.00 0.25 0.50 0.75 1.00
OSM 0.70 0.56
OSMR 0.71 0.61
OSM axis 0.87 0.82
PURSUIT (n = 87)
Spearman ρ
0.00 0.25 0.50 0.75 1.00
OSM 0.77 0.59
OSMR 0.85 0.80
OSM axis 0.89 0.82
ACT1 (n = 44)
Spearman ρ
0.00 0.25 0.50 0.75 1.00
OSM 0.80 0.73
OSMR 0.78 0.74
OSM axis 0.86 0.81
Full Spearman correlation
Partial Spearman correlation

### Supplementary figure S9

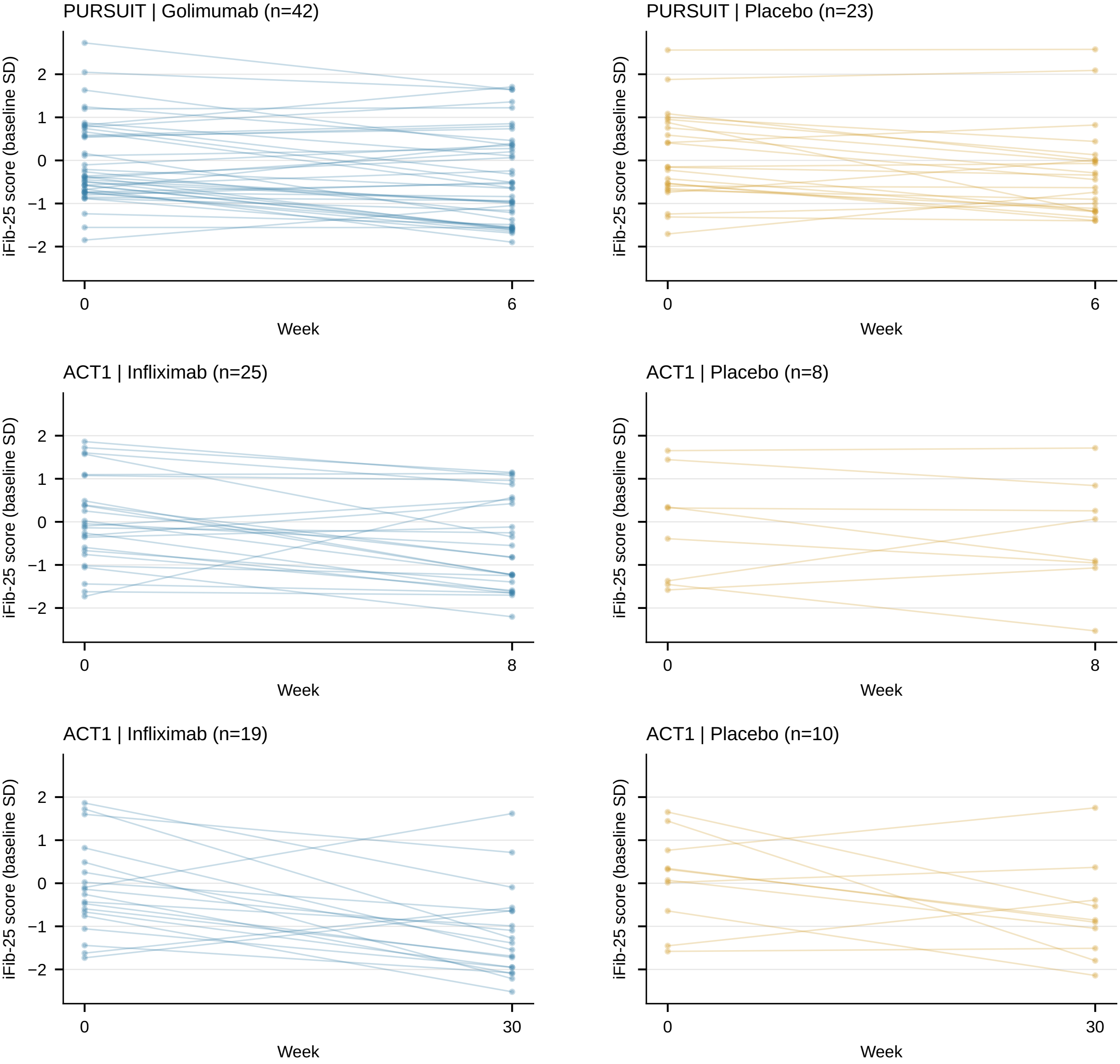

PURSUIT | Golimumab (n=42)
iFib-25 score (baseline SD)
2
1
0
−1
−2
0
6
Week
PURSUIT | Placebo (n=23)
iFib-25 score (baseline SD)
0
6
Week
ACT1 | Infliximab (n=25)
iFib-25 score (baseline SD)
2
1
0
−1
−2
0
8
Week
ACT1 | Placebo (n=8)
iFib-25 score (baseline SD)
0
8
Week
ACT1 | Infliximab (n=19)
iFib-25 score (baseline SD)
2
1
0
−1
−2
0
30
Week
ACT1 | Placebo (n=10)
iFib-25 score (baseline SD)
0
30
Week
