## Supplementary figure S3 for "Disentangling prognostic and treatment-specific associations of inflammatory fibroblast programmes in ulcerative colitis"

### A Extended severity correlations

| | UNIFI (n=550) | | | | | | | | PURSUIT (n=87) | | | | ACT1 (n=44) | | |
|---|---|---|---|---|---|---|---|---|---|---|---|---|---|---|---|
| | Mayo | CRP | FCP | LP neut.* | Epi. neut. | Inflam. | Epi. diff. | Inflam. 20 | Mayo | Inflam. | Epi. diff. | Inflam. 20 | Inflam. | Epi. diff. | Inflam. 20 |
| iFib-25 | 0.29* | 0.22* | 0.20* | -0.05 | 0.40* | 0.52* | -0.78* | 0.65* | 0.43* | 0.65* | -0.74* | 0.75* | 0.47* | -0.54* | 0.63* |
| iFib-10 | 0.30* | 0.23* | 0.19* | -0.10* | 0.44* | 0.59* | -0.79* | 0.71* | 0.41* | 0.64* | -0.70* | 0.74* | 0.52* | -0.55* | 0.66* |
| Li-5 | 0.28* | 0.21* | 0.17* | -0.09 | 0.41* | 0.51* | -0.75* | 0.64* | 0.40* | 0.54* | -0.65* | 0.65* | 0.37* | -0.50* | 0.52* |
| iFib-32 | 0.29* | 0.22* | 0.20* | -0.06 | 0.40* | 0.51* | -0.78* | 0.65* | 0.42* | 0.62* | -0.72* | 0.73* | 0.44* | -0.61* | 0.59* |
| Arijs-5 | 0.28* | 0.20* | 0.15* | -0.11* | 0.43* | 0.56* | -0.73* | 0.67* | 0.40* | 0.57* | -0.63* | 0.67* | 0.38* | -0.43* | 0.50* |
| IL11 | 0.26* | 0.22* | 0.18* | -0.08 | 0.39* | 0.47* | -0.67* | 0.59* | 0.39* | 0.51* | -0.60* | 0.61* | 0.37* | -0.46* | 0.51* |
| genFib | -0.17* | -0.15* | -0.15* | 0.07 | -0.30* | -0.47* | 0.52* | -0.51* | -0.27* | -0.47* | 0.53* | -0.51* | -0.31 | 0.10 | -0.31 |
| Friedrich M4 | 0.28* | 0.24* | 0.20* | -0.04 | 0.39* | 0.52* | -0.76* | 0.63* | 0.41* | 0.59* | -0.79* | 0.69* | 0.56* | -0.61* | 0.69* |
| Friedrich M5 | 0.32* | 0.24* | 0.19* | -0.11* | 0.49* | 0.69* | -0.76* | 0.78* | 0.42* | 0.71* | -0.74* | 0.79* | 0.65* | -0.54* | 0.76* |
| T: ABCA8+/WNT2B+/FOShi | 0.05 | 0.15* | 0.05 | -0.14* | -0.04 | -0.05 | 0.17* | -0.03 | -0.03 | -0.25* | 0.41* | -0.23* | 0.06 | 0.26 | 0.07 |
| T: ABCA8+/WNT2B+/FOSlo | 0.08 | 0.08 | 0.11* | -0.23* | 0.04 | 0.12* | -0.13* | 0.15* | -0.07 | 0.07 | -0.01 | 0.08 | -0.01 | -0.05 | -0.01 |
| T: C3hi/CCL19+ | -0.02 | -0.07 | -0.03 | -0.02 | -0.07 | -0.03 | 0.10* | -0.06 | 0.12 | -0.08 | 0.26* | -0.10 | -0.11 | -0.23 | -0.10 |
| T: C3hi/RSPO3+ | 0.18* | 0.17* | 0.19* | -0.13* | 0.25* | 0.25* | -0.50* | 0.35* | 0.22 | 0.24* | -0.47* | 0.34* | 0.09 | -0.51* | 0.21 |
| T: Myofibroblast | 0.11* | 0.07 | 0.11* | -0.04 | 0.16* | 0.16* | -0.36* | 0.24* | 0.05 | 0.26* | -0.45* | 0.30* | 0.26 | -0.65* | 0.37* |
| T: SOX6+/POSTN+ | -0.09* | 0.02 | 0.06 | 0.12* | -0.09 | -0.24* | -0.06 | -0.20* | -0.03 | -0.10 | -0.16 | -0.06 | -0.36* | -0.09 | -0.30 |
| T: THY1+/FAP+/PDPN+ | 0.11* | 0.05 | 0.08 | -0.12* | 0.15* | 0.25* | -0.18* | 0.26* | 0.19 | 0.19 | 0.10 | 0.18 | 0.04 | 0.11 | 0.00 |

-1 0 1

Spearman $\rho$ | * BH $q < 0.05$

### B Lamina propria neutrophil grade

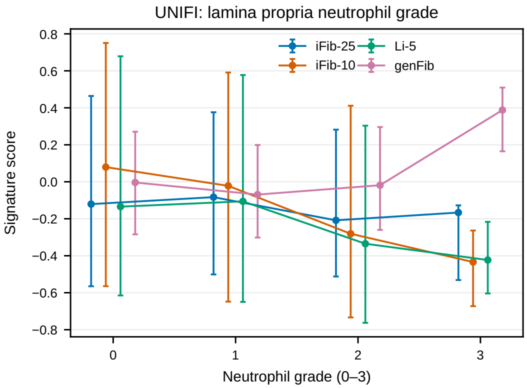


Unverified grading rubric; descriptive only.

iFib-25: $\rho = -0.054$ (95% CI −0.142 to 0.034)

$n = 493$; $q = 0.271$

### C Historical 20-gene inflammation score: shared-gene sensitivity

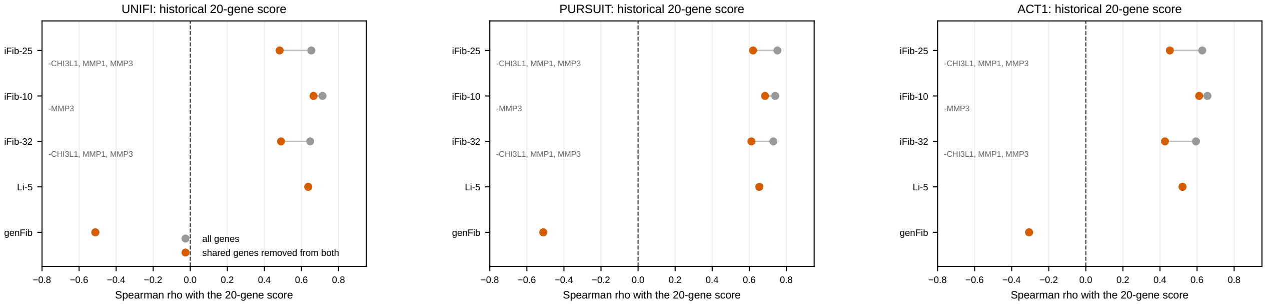


* LP grade coding unresolved. Historical 20-gene score is not the revised 17-gene score.
