## Supplementary figure S10 for "Disentangling prognostic and treatment-specific associations of inflammatory fibroblast programmes in ulcerative colitis"

### Independent Oxford single-cell characterization

21 UC donors · 39 pretreatment inflamed colon/rectum biopsies

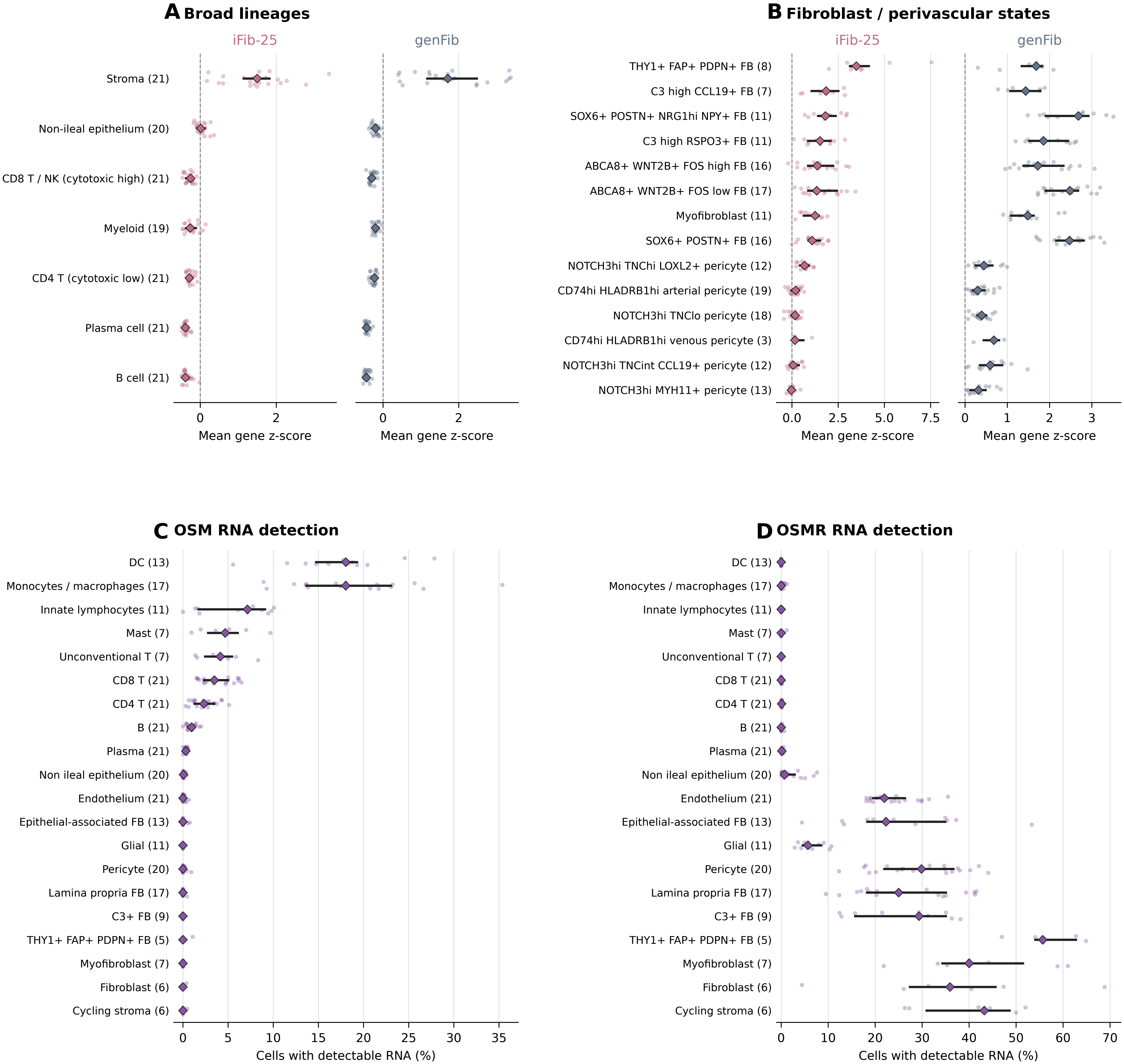



Each point = one donor–population summary; diamond = median; bar = IQR; parentheses = donor n.
