## Supplementary figure legends for "Disentangling prognostic and treatment-specific associations of inflammatory fibroblast programmes in ulcerative colitis"

### Supplementary Figure S1. Extended characterization of inflammatory fibroblast-associated and related transcriptional programmes.

(A) Mean standardized gene expression across 19 annotated cell populations from the Garrido-Trigo single-cell atlas (GSE214695). Values were derived from pooled cell-group expression profiles rather than donor-level measurements. Daggers indicate signatures derived from the same reference atlas, precluding independent cellular validation.

(B–D) Pairwise Spearman correlations between the 16 transcriptional scores in baseline mucosal biopsies from UNIFI (n = 550), PURSUIT (n = 87) and ACT1 (n = 44), respectively. Signature ordering was determined by average-linkage hierarchical clustering of correlation distances (1 − Spearman ρ) in UNIFI and retained across all three cohorts.

(E) Pairwise correlations between the six principal inflammatory fibroblast definitions before (open circles) and after (filled circles) removal of shared genes from both signatures. Comparisons involving IL11 were undefined after shared-gene removal (NA).

The 16 signature definitions, gene membership and provenance are provided in Supplementary Tables T1 and T2. The seven Thomas differential-expression lists (labelled T1–T7 within this figure) are unsigned comparators of unresolved directionality, not validated cell-state activity scores.

### Supplementary Figure S2. Relationships between fibroblast-associated transcriptional programmes and biochemical and molecular inflammation.

(A–B) Baseline iFib-25, iFib-10, Li-5 and genFib signature scores in relation to log10-transformed C-reactive protein (n = 544) and faecal calprotectin (n = 512) in UNIFI, respectively. Points represent individual patients and lines represent descriptive LOWESS smoothers.

(C) LOWESS curves illustrating the relationships between the four fibroblast-associated transcriptional scores and the 17-gene molecular inflammation programme in UNIFI, PURSUIT and ACT1.

All scores were calculated within cohorts using pretreatment mucosal transcriptomic data. The smoothers are descriptive and do not represent fitted causal relationships.

### Supplementary Figure S3. Extended disease severity correlations and sensitivity to shared gene membership.

(A) Spearman correlations between all 16 transcriptional definitions and available baseline disease measurements across UNIFI, PURSUIT and ACT1. Asterisks indicate Benjamini–Hochberg-adjusted q < 0.05 within each cohort and measurement family. The lamina propria neutrophil grade is included for completeness, although its grading rubric could not be verified.

(B) Fibroblast-associated signature scores according to recorded lamina propria neutrophil grade in UNIFI (n = 493). Points represent medians and error bars indicate interquartile ranges. The unresolved grading definition precludes a definitive biological interpretation.

(C) Spearman correlations between selected fibroblast-associated signatures and the historical 20-gene inflammation score before (grey) and after (orange) removal of shared genes from both scores. The genes removed from each pair are indicated. These analyses illustrate the contribution of overlapping gene membership to the observed correlations and support the use of the revised 17-gene molecular inflammation programme in subsequent analyses.

### Supplementary Figure S4. Distribution of baseline inflammatory fibroblast signature scores according to treatment allocation and clinical outcome.

Distributions of iFib-25, iFib-10 and Li-5 scores according to randomized treatment allocation and achievement of week-8 mucosal healing in UNIFI, week-6 clinical response in PURSUIT and week-8 clinical response in ACT1.

Violin plots represent kernel density estimates, boxes indicate medians and interquartile ranges, and whiskers extend to observations within 1.5 times the interquartile range. Individual points represent patients. Group sizes are indicated below each distribution.

Scores are expressed in cohort-specific standard deviation units. These plots are descriptive and no additional statistical comparisons were performed.

### Supplementary Figure S5. Sequential adjustment of inflammatory fibroblast signature associations with clinical remission and clinical response.

Arm-specific odds ratios and signature-by-treatment interaction odds ratios across models M0–M4 for iFib-25, iFib-10 and Li-5 in UNIFI week-8 clinical remission (top row) and PURSUIT week-6 clinical response (bottom row).

Model specifications correspond to Figure 5A. Points represent odds ratios per standard deviation increase in the baseline signature score, and error bars indicate nominal 95% Wald confidence intervals. The dashed horizontal line indicates an odds ratio of 1.

ACT1 is not included because the required baseline clinical severity measurements were unavailable for sequential adjustment.

### Supplementary Figure S6. Sensitivity of treatment interaction estimates to the molecular inflammation score definition.

Comparison of treatment interaction odds ratios obtained using the revised 17-gene molecular inflammation score and the historical 20-gene inflammation score in UNIFI week-8 mucosal healing and clinical remission.

Models include molecular inflammation alone, molecular inflammation with adjustment for baseline Mayo score and its treatment interaction, inflammatory fibroblast signature scores with corresponding clinical adjustment, and joint models of molecular inflammation and inflammatory fibroblast-associated transcription.

Joint models include treatment interactions for both molecular programmes and baseline Mayo score. Analyses are shown for iFib-25 and iFib-10. Points and horizontal lines represent interaction odds ratios and nominal 95% Wald confidence intervals, respectively.

The historical inflammation definition shares genes with the inflammatory fibroblast signatures, whereas the revised definition excludes these overlapping genes. The estimates without molecular inflammation in the model are identical for the two definitions.

### Supplementary Figure S7a–b. Modelled outcome probabilities and absolute treatment benefit across baseline iFib-25 scores.

(a) Modelled probabilities of favourable outcomes under active treatment and placebo. (b) Corresponding absolute probability differences between active treatment and placebo across baseline iFib-25 scores.

Rows represent models M0, M2 and M4. Columns represent UNIFI week-8 mucosal healing, UNIFI week-8 clinical remission, PURSUIT week-6 clinical response and ACT1 week-8 clinical response. Adjusted models were unavailable for ACT1.

Outcome probabilities were obtained by marginal standardization over the corresponding analytical population, retaining observed covariate values while setting the signature score and treatment allocation to the plotted values. Absolute treatment benefit is expressed as the difference between the standardized active-treatment and placebo probabilities in percentage points.

Curves are restricted to the central 90% of the observed signature-score distribution. Shaded areas represent pointwise 95% uncertainty intervals obtained from 4,000 parametric coefficient draws, paired between treatment arms. The dashed horizontal line in the absolute benefit panels indicates no difference.

These estimates are model-based standardized contrasts rather than observed treatment effects within randomized biomarker-defined subgroups. The uncertainty intervals reflect coefficient uncertainty conditional on the empirical covariate distribution.

### Supplementary Figure S8. Cross-cohort concordance of iFib-25 with OSM-related transcriptional measurements and sensitivity to molecular inflammation adjustment.

(A–B) Baseline iFib-25 scores against OSM, OSMR and the composite OSM axis in PURSUIT (n = 87) and ACT1 (n = 44), respectively. Individual points represent patients; Spearman correlation coefficients are indicated above each scatterplot. Scores are expressed in cohort-specific standard deviation units, with identical axis limits across panels. The corresponding UNIFI scatterplots are shown in Figure 6C.

(C) Full and partial Spearman correlations between iFib-25 and each OSM-related measurement in UNIFI (n = 550), PURSUIT (n = 87) and ACT1 (n = 44). Partial correlations account for the revised 17-gene molecular inflammation score using the rank-based partial correlation. Both the unadjusted and partial coefficients retain the original gene membership of the molecular programmes. Shared-gene removal is a separate sensitivity analysis (Figure 6D).

Correlations are descriptive and do not establish causal independence, mediation or ligand–receptor communication. No additional hypothesis tests were performed.

### Supplementary Figure S9. Individual longitudinal changes in inflammatory fibroblast-associated transcription in randomized treatment and placebo groups.

Individual paired iFib-25 scores at baseline and week 6 in PURSUIT (top row), baseline and week 8 in ACT1 (middle row), and baseline and week 30 in ACT1 (bottom row).

Active-treatment groups are displayed in blue and placebo groups in ochre. Each line connects two measurements from an individual patient. Scores are expressed in cohort-specific baseline standard deviation units using frozen baseline standardization parameters.

Each row represents the corresponding visit-specific paired analytical population; patients contributing to the two ACT1 follow-up analyses may overlap.

### Supplementary Figure S10. Independent single-cell characterization of inflammatory fibroblast-associated transcription and cellular localization of OSM and OSMR.

(A–B) Expression of the inflammatory fibroblast signature iFib-25 and genFib across broad cellular lineages (A) and published fibroblast and perivascular cell states (B) in the Oxford TAURUS single-cell dataset, independent of the signature derivation atlas. The analytical population comprises 39 pretreatment inflamed colonic and rectal biopsies from 21 patients with ulcerative colitis. Raw UMI counts and full library totals were summed across eligible biopsies within each donor and cellular population before normalization as log₂(CPM + 1). Programme scores are unweighted means of gene-wise standardized expression using a common gene-wise reference derived from eligible broad-lineage pseudobulks. All 25 genes of each definition were available. The two programmes retain their respective expression scales.

(C–D) Donor-level proportions of cells with at least one captured OSM (C) or OSMR (D) transcript across published major cellular populations in the same pretreatment cohort.

Broad-lineage and major-population summaries required at least 50 cells per donor-population unit, whereas fibroblast and perivascular cell-state summaries required at least 20 cells. Populations with at least three eligible donors are displayed. Individual points represent donor-level observations, diamonds indicate medians, and horizontal bars indicate interquartile ranges. The number of contributing donors is indicated in parentheses.

Programme scores describe transcriptional characteristics rather than cellular abundance. RNA detection does not establish protein expression, pathway activation or functional ligand–receptor communication.
